# Real-world genetic prevalence estimates of Factor V deficiency using large-scale genomic data

**DOI:** 10.64898/2026.12.16.26370124

**Authors:** Giulia Soldà, Nicole Ziliotto, Andrea Caricasole, Rosanna Asselta

## Abstract

Factor V (FV) deficiency is a rare autosomal recessive bleeding disorder, historically estimated at 1 per million. Emerging FV concentrates and engineered proteins reinforce the need to identify and stratify patients with FV deficiency. Estimating *F5* genetic prevalence from population data is challenging because FV has both procoagulant and anticoagulant activities: bleeding-associated variants must be distinguished from thrombosis-associated alleles, while missense effects are difficult to predict, particularly in the unstructured B domain. We developed an *F5*-specific pipeline integrating literature-curated bleeding-associated variants, exclusion of known prothrombotic alleles, tailored filtering of exon 13 variants, and benchmarking against curated *F5* missense sets. We applied this pipeline to gnomAD v4.1.0 and compared estimates with those from the partially overlapping Regeneron Genetics Center (RGC) Million Exome dataset. In gnomAD, 846 candidate variants yielded a calculated genetic prevalence of 19 per million under an autosomal recessive model, approximately 20-fold above previous evaluations. The recurrent missense variant p.Pro1816Ser substantially affected estimates, particularly in Ashkenazi Jews; excluding it reduced the global prevalence to 14 per million and the Ashkenazi estimate from 51.2 to 4.5 per 100,000. The RGC dataset yielded a global prevalence of 11.8 per million from 703 candidate variants. Ancestry-stratified analyses revealed heterogeneity, highlighting population-specific burdens obscured by global estimates. These findings suggest that historical clinical prevalence may underestimate the frequency of biallelic *F5* genotypes compatible with FV deficiency. However, genetic prevalence should not be equated with symptomatic disease, particularly given uncertain penetrance of recurrent alleles. Our approach and its ancestry-resolved estimates provide a basis for improved patient identification, therapeutic development, and equitable treatment planning, including populations traditionally underrepresented in genomic studies and clinical cohorts.

## INTRODUCTION

Coagulation factor V (FV) is an essential component of the coagulation cascade, synthesized primarily in the liver as a 330-kDa glycoprotein and released into the bloodstream in an inactive form (procofactor). Upon activation, FV along with activated factor X (FXa), contributes to the formation of the prothrombinase complex, which is necessary for the rapid generation of thrombin [Duga et al 2004; Troisi et al., 2023]. Beyond this canonical procoagulant function, FV also exhibits anticoagulant properties. In its activated form, it acts as a critical cofactor for activated protein C (APC) in the proteolytic cleavage of activated Factor VIIIa (FVIIIa), thereby downregulating thrombin generation. Moreover, FV serves as a cofactor for tissue factor pathway inhibitor-α (TFPIα), facilitating the formation of the FXa–TFPIα–FV complex, which potently inhibits the prothrombinase activity. These dual, context-dependent roles position FV as a key modulator of hemostasis, integrating pro- and anticoagulant pathways to maintain the delicate balance of coagulation [Dahlbäck, 2016; Mohapatra et al., 2024].

FV deficiency or parahemophilia (Online Mendelian Inheritance in Man, OMIM #227400; https://www.omim.org/) is a rare autosomal recessive bleeding disorder that affects both sexes equally, with an estimated prevalence in the general population of 1 in 1 million [Paraboschi et al, 2020]. Although no specific ethnicity has been linked to increased susceptibility, the condition is more frequently observed in regions with high rates of consanguinity [Asselta and Peyvandi, 2009]. The most prevalent forms of FV deficiency involve quantitative defects, with FV antigen levels ranging from mildly reduced to undetectable. In contrast, qualitative defects, characterized by normal or moderately decreased antigen levels but reduced FV coagulant activity, are considerably rarer [Asselta et al., 2006; Dahlbäck, 2016]. The disease manifests similarly to other clotting factor deficiencies, with symptoms ranging from mild bleedings, such as epistaxis, hematomas, easy bruising, and menorrhagia, to more severe events, including gastrointestinal or central nervous system hemorrhages [Asselta and Peyvandi, 2009]. FV deficient individuals are usually homozygous or compound heterozygous for pathogenic variants in the *F5* gene, which is located on chromosome 1q24.2 and is composed of 25 exons spanning 75 kb. Heterozygous carriers have approximately half-normal levels of FV and are usually asymptomatic. To date, 363 unique *F5* gene variants in the *F5* gene are known (https://www.factorv-db.org/), from about 800 individual cases, with only 199 genetic defects classified as pathogenic [Efthymiou et al. 2023].

Currently, fresh frozen plasma (FFP) is the only established treatment for FV deficiency [Menegatti and Peyvandi, 2019]. Platelet transfusions, plasma concentrates containing multiple clotting factors (e.g., Octaplas®), and antifibrinolytics may also be used, but remain suboptimal because of alloimmunization risks or incomplete factor replacement [Pasca et al., 2026; Salooja et al., 2000; Heger et al., 2009]. A plasma-derived FV concentrate, first developed experimentally in 2018, corrected laboratory measures of coagulation and recently received EMA orphan-drug designation [Bulato et al., 2018; https://www.ema.europa.eu/en/medicines/human/orphan-designations/eu-3-26-3228]. Recombinant activated FV (superFVa) is also in preclinical development [Joseph et al., 2022]. Unlike hemophilia A and B, for which non-replacement and rebalancing therapies are available, the pipeline for rare bleeding disorders remains limited; no rebalancing agent is approved or in late-stage trials specifically for congenital FV deficiency [Van Thillo and Hermans, 2025; Pasca et al., 2026]. Further therapeutic development will depend on accurate diagnosis and patient stratification by the functional impact of *F5* variants, since plasma FV levels alone do not reliably predict severity or treatment needs [Peyvandi and Menegatti, 2016].

In this context, assessing the real-world genetic prevalence of FV deficiency, especially if it proves to be higher than previously reported, as has been observed with other congenital plasma factor deficiencies (e.g., factor XI deficiency, vWF, and aceruloplasminemia) [Asselta et al., 2017; Ziliotto et al., 2025; Seidizadeh et al. 2026]. A clearer understanding of the epidemiology of FV deficiency would inform public health strategies, justify investments in therapeutics development, ensure broader access to treatment, and enable personalized treatments based on the combined assessment of *F5* genotypes and bleeding phenotypes in patients. By combining accurate diagnostics with epidemiological insight, we can accelerate drug development and extend the benefits of new therapies to the widest possible patient population [DePablo-Moreno et al., 2023]. Currently, large multi-ancestry databases and machine-learning tools support real-world estimates of genetic prevalence and provide pathogenicity prediction of germline variants, particularly missense changes whose impact is more difficult to assess.

Here, we used two of these resources, namely the Genome Aggregation Database (gnomAD) v4.1.0 and Regeneron Genetics Center (RGC) v1.1.3 population data, as a discovery and validation datasets, respectively, to estimate the genetic prevalence of FV deficiency worldwide.

## MATERIALS AND METHODS

### Data acquisition

The discovery dataset included 6,228 single nucleotide variants (SNVs) retrieved from gnomAD v.4.1.0 [Guez et al., 2026] and mapping to the Matched Annotation from NCBI and EMBL-EBI (MANE) transcript ENST00000367797/NM_000130 of the *F5* gene (hg38 genomic coordinates chr1:169,511,950-169,586,588) for variant reporting (data download: October 25^th^ 2024). Data were derived from either exome or genome sequencing of 807,162 samples of various genetic ancestry (Table 1). In addition, 8 structural loss-of-function (LoF) variants (7 deletions and 1 translocation) were retrieved from gnomAD structural variants (SV) dataset v.4.1.0, deriving from 63,046 genomes.

**Table 1.** Description of the discovery and validation databases.

|  | **gnomAD (discovery)** | **RGC (validation)** |
|---|---|---|
| Ancestry |  |  |
| **All** | **807,162** | **821,979** |
| European (including Finns)* | 622,057 | 617,383 |
| African/African American | 37,545 | 49,408 |
| Admixed American/ Indigenous American | 30,019 | 54,601 |
| South Asian | 45,546 | 40,668 |
| East Asian | 22,448 | 15,006 |
| Ashkenazi Jewish | 14,804 | 13,234 |
| Middle Eastern | 3,031 | 3,903 |
| Other/Unknown | 31,712 | 27,776 |
| Sex distribution |  |  |
| % Females | 50.33 | 56.47 |

**\***European individuals included in the two datasets are essentially overlapping.

The validation dataset included 5,104 SNVs (4,848 nucleotide substitutions and 256 indels) passing quality control (QC) filter from the RGC Million Exome Variant Browser [Sun et al., 2024]. Summary statistics from 821,979 unrelated individuals representing various ancestries (Table 1) were obtained (v1.1.3, data update 4 October 2023). Among these, European individuals correspond to Finnish and non-Finnish Europeans in gnomAD (Including UK biobank data). Although the RGC and its collaborators (collectively, the “Collaborators”) were the source of the data, they bear no responsibility for the analyses or interpretations of the data presented here. Any opinions, insights, or conclusions presented herein are those of the authors and not of the Collaborators. This research has been conducted using the UK Biobank Resource under application number 26041.

Known literature-curated pathogenic *F5* variants were retrieved from the Human Gene Mutation Database (HGMD) Professional (Qiagen, Hilden, Germany). Specifically, we retrieved 37 pro-thrombotic variants (of which 30 annotated in gnomAD) and 226 hemorrhagic variants, including single nucleotide substitutions, small insertions/deletions, and structural variants (i.e., gross deletions and complex rearrangements).

### Definition of a gene-specific filter for missense variant pathogenicity prediction

A benchmark dataset for disease-causing variants was obtained by selecting rare missense variants that were annotated either in HGMD (only hemorrhagic variants) or in Clinvar (https://www.ncbi.nlm.nih.gov/clinvar/) as pathogenic and likely pathogenic, and present in gnomAD (N=69). Likewise, a benchmark dataset for likely benign/tolerated variants was obtained by selecting rare missense variants annotated in gnomAD with Combined Annotation Dependent Depletion (CADD) [Rentzsch et al., 2019] phred score ≤10 (N=741). We then tested different tools (i.e., Rare Exome Variant Ensemble Learner, REVEL, and/or AlphaMissense) [Ioannidis et al., 2016; Cheng et al., 2023] and thresholds to assess the sensitivity and specificity in correctly discriminating true disease-causing variants to include in genetic prevalence estimations (Supplementary Table 1). Briefly, we tested REVEL, AlphaMissense, or a combination of the two. For REVEL, we tested three different score thresholds with decreasing stringency: ≥0.932, ≥0.773, or ≥0.5. The first two thresholds correspond to “strong” and “moderate” evidence of variant pathogenicity according to ClinGen recommendations [Pejaver et al., 2022], the latter correspond to the threshold defined in the original REVEL paper [Ioannidis et al., 2016], and previously adopted in our own estimates of the genetic prevalence of FV deficiency [Paraboschi et al., 2020]. For AlphaMissense, we tested the default score threshold for pathogenicity (≥0.564) and a lower custom threshold (≥0.45) defined based on the distribution of AlphaMissense scores of the *F5* variants included in our benchmark datasets.

Sensitivity, specificity, positive and negative likelihood ratio, and accuracy were calculated using the Medcalc online tool (https://www.medcalc.org/en/calc/diagnostic_test.php).

### Variant selection

Potentially pathogenic FV deficiency variants were selected using both gene-specific and variant-specific filtering criteria (Figure 1A). Given the dual role of FV in coagulation and thrombosis, we excluded known variants with a documented thrombotic effect based on HGMD annotation and literature (Supplementary Table 2); also, specific filtering was performed on variants affecting exon 13, which encodes the FV B domain and contains stretches of repeated sequences. The exact folding of this domain is not known, and even the artificial-intelligence based AlphaFold algorithm [Jumper et al., 2021] fails to accurately predict its 3D structure (Figure 1B). Based on a comparison with known pathogenic variants in the HGMD benchmark dataset, we tested whether the distribution of variants according to the predicted functional effect was significantly different from the distribution in gnomAD, considering only the variants located in exon 13 (Figure 1C). We then filtered out in-frame insertions/deletions in exon 13 to obtain a set of variants with similar distribution to the HGMD benchmark (p=0.31, not significant, Figure 1C).

**Figure 1:**
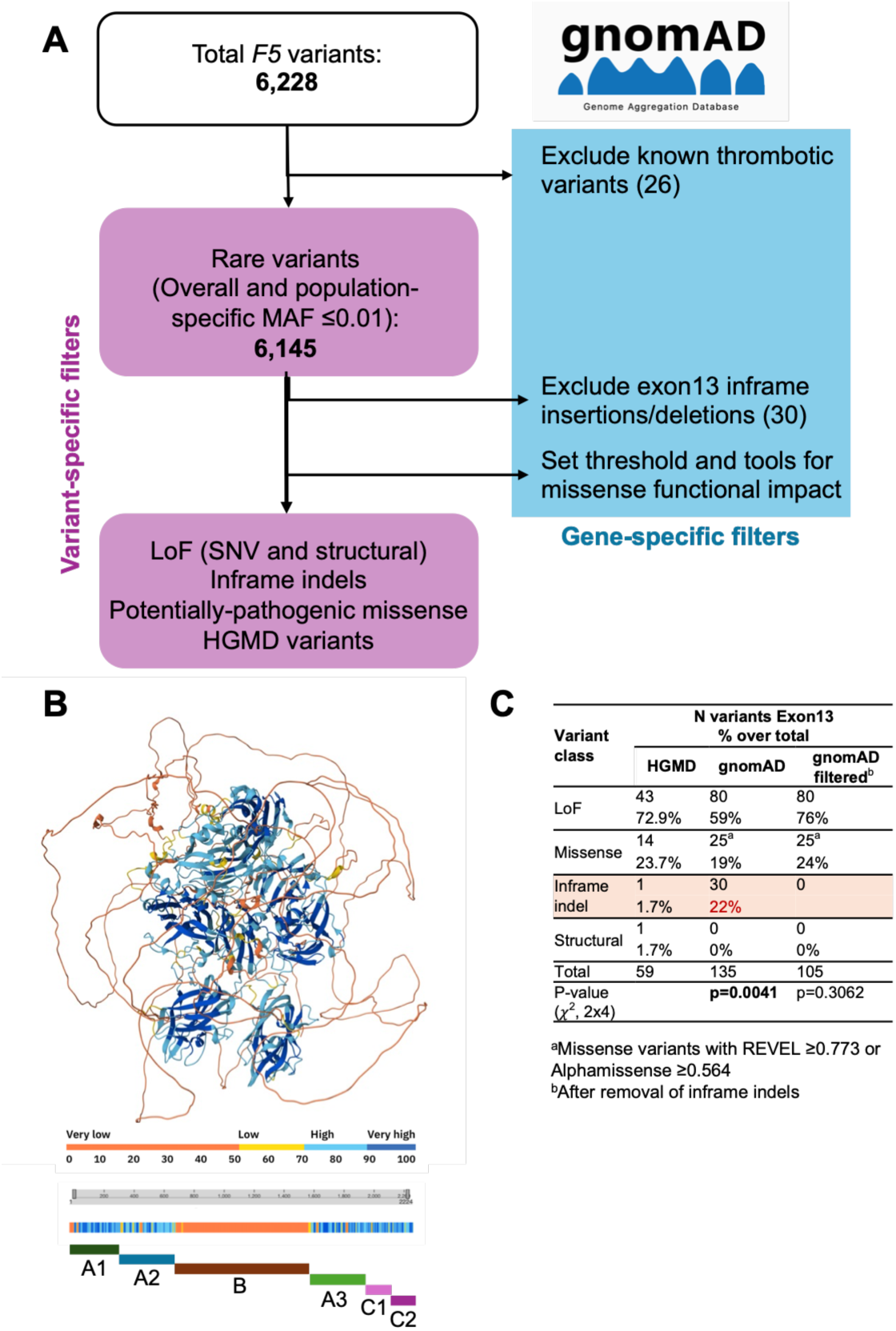
Workflow of the selection of putative *F5* pathogenic variants from population data. **A)** Variant-selection workflow applied to gnomAD *F5* variants. Rare variants were selected according to the overall and population-specific MAF thresholds and subsequently refined using variant-specific filters, including the exclusion of known thrombotic variants and exon 13 in-frame insertions/deletions (indels). Gene-specific filters were then used to retain variant classes consistent with the mutational spectrum of FV deficiency, including SNVs and structural loss-of-function variants, in-frame indels, potentially pathogenic missense variants, and disease-causing missense mutations as reported in the HGMD Professional database. **B)** 3D FV protein structure (obtained from the AlphaFold protein structure database; ID number: AF-P12259-F1) and A1-A2-B-A3-C1-C2 domain organization used to guide the gene-specific prioritization of candidate pathogenic variants and to support the definition of missense variant filtering criteria. The FV monomeric structure is color-coded based on the predicted local distance difference test (pLDDT) score, which reflects an estimate of local confidence for each amino acid residue (scale from 0 to 100). A linear representation of the pLDDT along the FV protein sequence (from the N to the C terminus of the protein) is reported below the 3D structure. Regions with pLDDT>90 are expected to be modelled to high accuracy; those with 70<pLDDT<90 are expected to be modelled well; those with pLDDT 50<pLDDT<70 are low confidence; pLDDT<50 is a reasonably strong predictor of disorder, i.e., it suggests such a region is either unstructured in physiological conditions or only structured as part of a complex. **C)** Performance of the gene-specific filtering strategy for different types of variants. Different pathogenicity-prediction approaches and score thresholds were evaluated against benchmark variant sets to identify the most appropriate criteria for selecting putative FV deficiency-causing variants from population data.

Concerning variant-specific filters, we selected rare variants only, defined as having an overall or population-specific minor allele frequency (MAF) ≤1% (thus excluding 21 variants with higher frequency in specific ancestries; Supplementary Table 3). In addition, only variants potentially impacting on FV function were retained. These included: LoFs (stop gain, frameshift, or splice site variants), missense selected with the combination of REVEL and AlphaMissense that gave maximum specificity with the higher sensitivity (i.e., REVEL with moderate stringency, threshold 0.773, or AlphaMissense with default threshold), other coding (i.e., in-frame indels, stop loss, start loss), structural LoFs (i.e., gross deletions).

Based on the above-mentioned criteria, the discovery dataset (gnomAD) included a total of 846 variants, whereas the validation dataset included 703 variants (Table 2, Supplementary Tables 4 and 5), with 492 variants shared by both datasets.

**Table 2.** Variant class distribution in the analyzed datasets.

| **Rare *F5* variants<sup>a</sup>, excluding known thrombotic** | **gnomAD<br>(discovery)** |  | **RGC<br>(validation)** |  | **HGMD<br>(benchmark)** |
|  | **All** | **Potentially pathogenic** | **All** | **Potentially pathogenic** | **Known pathogenic** |
|---|---|---|---|---|---|
| Total | 6153 | 846 | 5036 | 703 | 226 |
| Synonymous | 973 | Not included | 818 | Not included | 0<sup>b</sup> |
| LoF: | 284 | 284 | 216 | 216 | 104 |
| *Stop gain* | *115* | *115* | *90* | *90* | *29* |
| *Splicing* | *48* | *48*<sup>c</sup> | *39* | *39* | *25* |
| *Frameshift* | *121* | *121* | *87* | *87* | *50* |
| Missense | 2563 | 531<sup>d</sup> | 2137 | 466 | 115 |
| Other coding | 50 | 20 | 31 | 19 | 3 |
| *Inframe indel* | *47* | *17<sup>f</sup>* | *28* | *16* | *3* |
| *Start loss* | *1* | *1* | *1* | *1* | *0* |
| *Stop loss* | *2* | *2* | *2* | *2* | *0* |
| Structural LoF | 8 | 8 | na | na | 4 |
| Noncoding (UTR, intronic) | 2275 | 3<sup>e</sup> | 1834 | 2<sup>e</sup> | 0 |

<sup>a</sup>MAF (minor allele frequency) ≤1%;
<sup>b</sup>Synonymous variants with documented effect on *F5* splicing are included in the LoF group;
<sup>c</sup>Only variants affecting the splicing acceptor or donor sites are included;
<sup>d</sup>Variants selected with a REVEL threshold of ≥0.773, or a AlphaMissense threshold of ≥0.564, or present in HGMD independently from thresholds;
<sup>e</sup>Intronic variants reported in HGMD as disease-causing (splice variants);
<sup>f</sup>Excluding inframe indels in exon 13 (Figure 1).
UTR, untranslated region.

To derive population-specific allele frequencies from the RGC Million Exome database, the full list of chromosome 1 variants was downloaded in Variant Call Format (VCF), and filtered to obtain information on the 703 selected pathogenic *F5* variants. These were matched to the RGC VCF using chromosome, genomic position, reference allele and alternate allele. Global and ancestry-specific alternate allele counts (AC), allele numbers (AN) and allele frequencies (AF) were extracted from the VCF INFO fields using bcftools v.1.13 [RRID:SCR_005227; Danecek et al., 2021]. RGC ancestry-specific AC and AN are probabilistic estimates and were therefore retained as continuous values without rounding. For downstream analyses, AF were recalculated as the ratio of AC to AN, while the frequencies reported in the VCF were retained for QC purposes. RGC African, East Asian, Middle Eastern, South Asian, Finnish, Ashkenazi Jewish, and Amish groups were mapped to their closest gnomAD counterparts. To improve comparability with the gnomAD non-Finnish European ancestry group, a derived RGC European non-Finnish/non-Ashkenazi group was generated by subtracting the Finnish and Ashkenazi Jewish probabilistic AC and AN from the continental European values before recalculating AF. As a secondary analysis, the continental RGC European group was also compared with a combined gnomAD European group obtained by pooling the Finnish and non-Finnish European populations, reflecting the ancestry definition adopted by the 1000 Genomes Project [https://www.internationalgenome.org/; Fairley et al., 2020] and used in the RGC browser. RGC Indigenous American and Mexican ancestries were not considered equivalent to the gnomAD Admixed American group. Original RGC ancestry fields were retained alongside the harmonized variables (Supplementary Table 5).

### Genetic prevalence estimates

Carrier frequencies and prevalence estimate for FV deficiency on the discovery cohort (gnomAD) were calculated with the Genetic Prevalence Estimator (GeniE, https://genie.broadinstitute.org/) [Baxter et al., 2026], which uses gnomAD AF to assess the genetic prevalence of autosomal recessive diseases. We selected the GeniE simplified model, which is based on the Hardy-Weinberg equation for the calculation of genetic prevalence, and the GeniE manual function to submit our custom dataset of 846 potentially pathogenic *F5*-deficiency variants (discovery dataset). As comparison, prevalence estimate was also calculated using the GeniE “recommended” *F5* set of variants (N=377), which uses a REVEL threshold of 0.932 to define pathogenic variants, including ClinVar variants annotated as “Pathogenic”, or “Likely pathogenic”, or “Conflicting interpretations”.

Variants retrieved from the RGC population sequencing database and selected with the same criteria applied for the discovery dataset were used for prevalence estimates. For each variant, AC, total AN, and MAF were extracted. FV deficiency was modeled as an autosomal recessive disorder, in which disease manifests in individuals carrying biallelic pathogenic variants, either in the homozygous or compound heterozygous state. To ensure reproducibility and scalability, we developed a custom R script to perform all frequency-based calculations. Within this framework, AF were computed as q*_i_* = AC*_i_*/AN, and the cumulative pathogenic allele frequency (q) was obtained by summing allele frequencies across all pathogenic *F5* variants (*q* = ∑*_i_ q_i_*). Assuming Hardy-Weinberg equilibrium and independence of rare variants, the expected genetic prevalence of FV deficiency was estimated as the square of the cumulative pathogenic allele frequency (q^2^), which captures both homozygous and compound heterozygous genotypes. Carrier frequency was estimated as 2*q*, under the assumption that *q* ≪ 1. The same R-based computational pipeline was applied independently to each population subgroup.

More details on the method are provided in the Supplementary Material (Supplementary Note and Supplementary Code).

### Statistical analyses

Ad-hoc statistical analyses on the gnomAD/RGC datasets were performed using R v.4.3.2 [R Core Team, 2023]. All tests were two-sided and P values <0.05 were considered statistically significant.

Observed numbers of homozygous individuals were compared with those expected under Hardy-Weinberg equilibrium using exact binomial tests. Because homozygous pathogenic genotypes are rare, the binomial model provides an exact probability distribution without relying on asymptotic approximations. Population-specific observed homozygote counts were unavailable in the public RGC VCF and were therefore not included in the validation analyses.

Differences in variant-class distributions between gnomAD and RGC were assessed using χ² tests. Concordance between gnomAD and RGC was assessed using Spearman’s rank correlation and Pearson’s correlation coefficient, both for AF of variants shared between the two datasets and for population-stratified genetic prevalence estimates across matched ancestry groups.

To identify the variants contributing most to the predicted genetic burden of FV deficiency, candidate pathogenic variants were ranked according to their proportional contribution to the cumulative pathogenic AF. For the global analysis, variant AF was calculated as the ratio of AC to AN reported in gnomAD, and the contribution of each variant was computed as AFi/∑AF, where ∑AF represents the cumulative AF of all candidate pathogenic variants. Population-specific analyses were performed independently for each gnomAD ancestry group using population-specific AC and AN values. Variants were ranked in descending order of contribution, and cumulative contribution was calculated as the cumulative sum of individual contributions. Pareto plots were generated to visualize the proportion of the total pathogenic allele burden explained by the highest-ranking variants, and summary statistics were calculated to determine the number of variants accounting for 80% of the cumulative burden. Similar analyses were performed for the RGC dataset. Because RGC ancestry-specific AC are probabilistic estimates, variants with fractional positive AC were retained in ancestry-specific burden and Pareto analyses. Consequently, the number of ranked variants may exceed the number that would be obtained using integer AC thresholds. Thresholding probabilistic ancestry-specific AC at either 0.5 or 1 disproportionately removed cumulative AF in some ancestry groups, particularly Finnish and Middle

Eastern populations. Therefore, all positive probabilistic AC were retained in the primary ancestry-specific burden analyses.

Sensitivity analyses were performed by recalculating cumulative pathogenic AF, carrier frequency, and expected genetic prevalence after excluding recurrent missense alleles with substantial impact on estimates.

For ancestry-specific analyses, correlations were calculated using shared variants with a non-zero allele frequency in at least one of the two datasets for the ancestry considered, thereby excluding variants with zero frequency in both resources. The overlap of the independently ranked top five variants contributing to the predicted pathogenic allele burden was quantified using the Jaccard index.

Figures were generated in R using ggplot2 [Wickham, 2016].

## RESULTS

### Development of a *F5*-specific pipeline for selection of disease-causing variants

To estimate the real-world genetic prevalence of FV deficiency, we first analyzed *F5* variation in gnomAD v.4.1.0, which includes more than 6,200 SNVs from approximately 807,000 individuals, together with structural LoFs identified in over 63,000 genomes.

Because pathogenic *F5* variants underlying FV deficiency are not limited to LoF alleles, we developed a custom workflow to capture the broader mutational spectrum reported in affected patients, including missense variants, in-frame indels, and structural variants (Table 2). Potentially pathogenic FV deficiency variants were therefore selected using both gene-specific and variant-specific filtering criteria (see Methods and Figure 1A). In addition, we implemented a dedicated pipeline to define the most appropriate in silico tool or combination of tools (i.e., REVEL and/or AlphaMissense), together with optimized pathogenicity-score thresholds, for the identification of missense variants potentially causing FV deficiency. To this aim, we benchmarked REVEL and AlphaMissense predictions against a curated set of 69 disease-causing *F5* missense mutations reported both in HGMD Professional and gnomAD, together with 741 rare *F5* missense variants predicted to be likely benign based on a low CADD phred score (≤10). Different standalone and combined predictor-based strategies were then evaluated in terms of sensitivity, specificity, likelihood ratios, and overall accuracy (Supplementary Table 1). Excluding combinations in which the number of false positives was 0 (which is unlikely to happen in a real-world scenario), we then chose the settings which ensured maximum specificity (99.87%) with the higher sensitivity (79.71%). This corresponded to prediction of pathogenicity using either REVEL with moderate stringency (threshold 0.773) or AlphaMissense with default threshold (0.564). The calculated accuracy with these settings is 98.15% (Supplementary Table 1). In this way, we aimed at maximizing the number of likely pathogenic variants present in population databases while trying not to overestimate prevalence.

Hence, the final dataset (discovery dataset) included a total of 846 rare bleeding *F5* variants comprising 838 SNVs and 8 structural LoFs. Among SNVs: 284 LoFs, 17 in-frame insertion/deletions (excluding those in exon 13; see Methods for details), 2 stop loss, 1 start loss, 517 missense variants meeting the defined criteria for pathogenicity, as well as 17 pathogenic HGMD variants (14 missense and 3 splicing variants outside the canonical splice sites) that would not be included based on our defined criteria (Table 2, Supplementary Table 4).

### Potentially pathogenic *F5* variants are distributed across the FV protein and show population-specific allele-frequency patterns

The identified 838 potentially pathogenic *F5* SNVs of the discovery dataset were distributed across the entire FV protein sequence, spanning all major functional domains (A1, A2, B, A3, C1, C2) [Ruben et al., 2021], with no restriction to a single mutational hotspot or protein region (Figure 2A). Missense variants accounted for most of the selected dataset, representing 531 of 838 variants (63.4%). However, their distribution was highly domain-dependent: missense variants were predominantly located in the structured A domains and in the C2 domain, whereas only a small fraction mapped to the B domain (25 variants, corresponding to 3.0% of the entire dataset). In contrast, non-missense variants (36.6%) showed a relatively broader distribution across the FV sequence, with 77 of 838 variants (9.2%) located in the B domain. Accordingly, approximately three quarters of the variants mapping to the B domain were non-missense variants.

**Figure 2.**
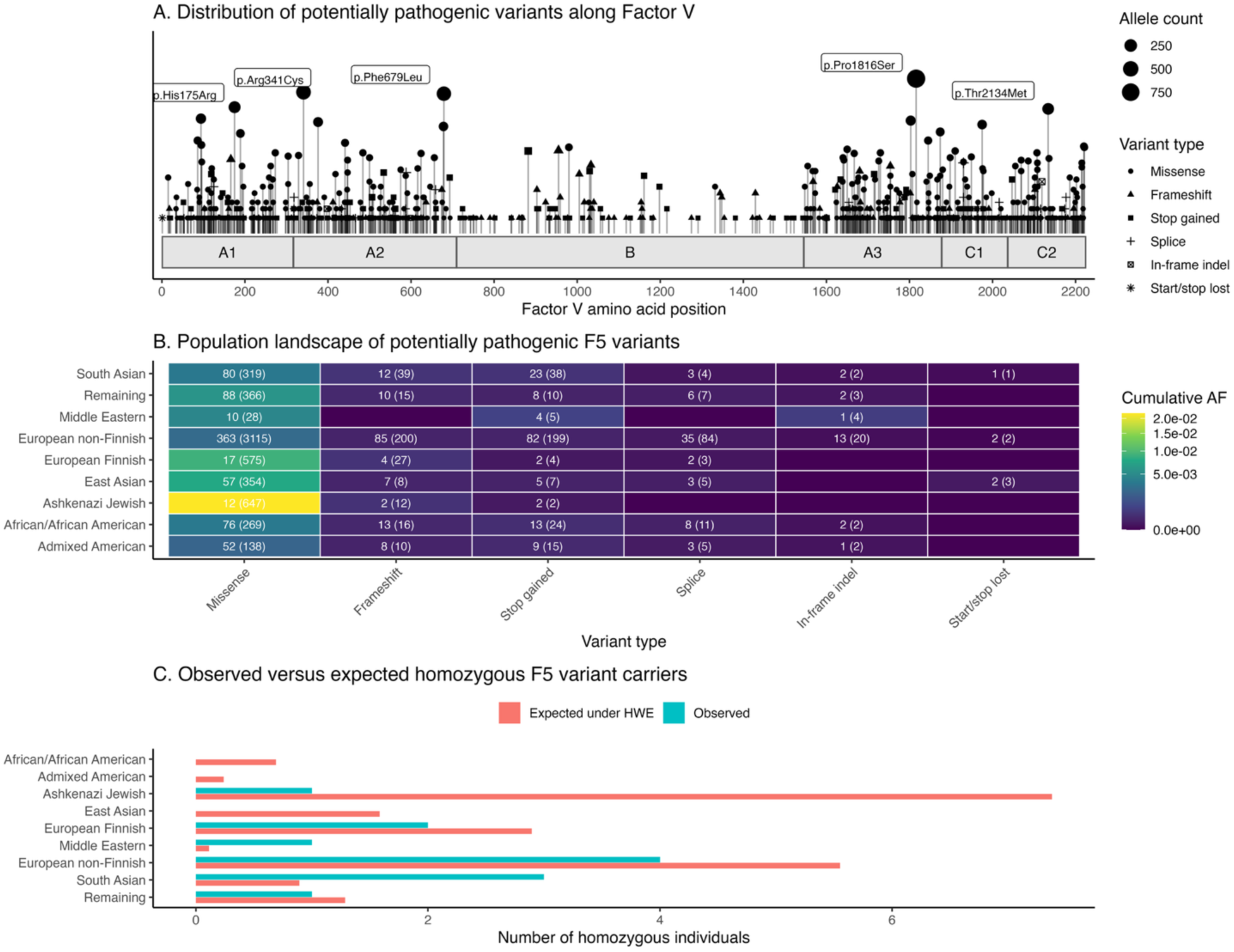
Distribution, population burden, and observed homozygosity of potentially pathogenic *F5* variants in gnomAD. **A)** Potentially pathogenic variants are mapped along the FV protein sequence according to the canonical A1-A2-B-A3-C1-C2 domain organization. Each point represents one variant. Point shape indicates the mutation type, and the point size is proportional to the total allele count (AC). Splice and intronic variants without a direct protein annotation were approximately positioned using the nearest coding nucleotide inferred from the cDNA annotation. The five variants with the highest total AC are labeled. **B)** Heatmap showing the cumulative allele frequency of potentially pathogenic *F5* variants by population and mutation type. Numbers inside the cells indicate the number of distinct variants followed by the total AC in parentheses: n variants (total AC). **C)** Observed and expected numbers of homozygous carriers in each population. Expected values were calculated under Hardy-Weinberg equilibrium as q^2^×N, where q is the cumulative allele frequency of potentially pathogenic *F5* variants in each population, and N is the number of sampled individuals, approximated as the allele number divided by two.

We then examined the population landscape of potentially pathogenic *F5* variants by aggregating AC and cumulative AF across gnomAD genetic ancestry groups (Figure 2B). Potentially pathogenic variants were detected in all analyzed populations, but their burden differed markedly according to ancestry and variant class. Missense variants accounted for the largest number of distinct variants and AC across populations, in line with their major contribution to the selected pathogenic spectrum. However, normalization by AN revealed substantial difference in cumulative pathogenic AF across populations. The highest cumulative AF was observed in the Ashkenazi Jewish population (0.022), whereas the lowest value, after excluding the small Amish group, was observed in Admixed Americans (0.0028). Notably, although the non-Finnish European population showed by far the highest absolute AC, reflecting its large representation in gnomAD, its cumulative AF was comparatively low (0.0031) and did not represent the highest population burden after normalization.

Across populations, the observed numbers of homozygous carriers closely matched those expected under Hardy-Weinberg equilibrium (Supplementary Table 6). No significant deviations were detected after multiple-testing correction, although a nominal difference was observed in the Ashkenazi Jewish population before correction. These results suggest that population-specific differences are largely attributable to random sampling variation, supporting the robustness of the variant selection strategy and its use for population-based prevalence estimates.

### GnomAD-based *F5* variant analysis reveals substantially higher FV deficiency genetic prevalence than previously reported

Genetic prevalence estimates for FV deficiency were calculated using the GeniE, on two sets of variants: our custom list of 846 bleeding-only variants, and the list of 377 variants defined by GeniE default parameters. The two estimates, calculated in the overall gnomAD population, differ markedly (Table 3), with the GeniE recommended dataset giving a similar result (1 per million individuals) to our previous estimate [Paraboschi et al. 2020], whereas the global estimate calculated with our custom dataset is about 20 times higher (19 per million). In particular, the prevalence rate in the European (non-Finnish) population is 10.8 per million, while the prevalence in Ashkenazi Jews is 51 per 100,000 individuals, a much higher prevalence rate than in the other populations (Table 3).

**Table 3.** Genetic prevalence estimates of FV deficiency using GeniE in the gnomAD dataset.

|  | **GeniE recommended (N=377)** |  | **GeniE Custom (N=846)** |  | **GeniE Custom (N=845) without rs141977229 (p.Pro1816Ser)** |  |
| **Genetic ancestry group** | **Genetic prevalence** | **CCR** | **Genetic prevalence** | **CCR** | **Genetic prevalence** | **CCR** |
|---|---|---|---|---|---|---|
| **Total** | **0.100 / 100,000** | **1 / 501** | **1.869 / 100,000** | **1 / 116** | **1.387 / 100,000** | **1 / 135** |
| African/African-American | 0.083 / 100,000 | 1 / 550 | 2.110 / 100,000 | 1 / 109 | 2.049 / 100,000 | 1 / 111 |
| Admixed American | 0.128 / 100,000 | 1 / 442 | 0.888 / 100,000 | 1 / 168 | 0.888 / 100,000 | 1 / 168 |
| Ashkenazi Jewish | 0.231 / 100,000 | 1 / 329 | 51.178 / 100,000 | 1 / 23 | 4.545 / 100,000 | 1 / 75 |
| East Asian | 0.244 / 100,000 | 1 / 321 | 7.064 / 100,000 | 1 / 60 | 6.952 / 100,000 | 1 / 60 |
| European (Finnish) | 0.066 / 100,000 | 1 / 617 | 8.940 / 100,000 | 1 / 53 | 8.560 / 100,000 | 1 / 55 |
| Middle Eastern | 0.882 / 100,000 | 1 / 169 | 3.059 / 100,000 | 1 / 91 | 3.059 / 100,000 | 1 / 91 |
| European (non-Finnish) | 0.082 / 100,000 | 1 / 552 | 1.078 / 100,000 | 1 / 153 | 0.857 / 100,000 | 1 / 171 |
| Remaining | 0.145 / 100,000 | 1 / 415 | 4.968 / 100,000 | 1 / 71 | 3.765 / 100,000 | 1 / 82 |
| South Asian | 0.258 / 100,000 | 1 / 312 | 2.396 / 100,000 | 1 / 103 | 2.396 / 100,000 | 1 / 103 |

Total genetic prevalence rate is bolded. CCR, Cumulative carrier frequency

To better interpret ancestry-specific prevalence patterns, we identified the five most recurrent potentially pathogenic *F5* variants globally and within each gnomAD population (Figure 2A, Figure 3, and Supplementary Table 7A). This analysis showed that population-level estimates were strongly influenced by a small number of recurrent alleles with marked ancestry enrichment. The clearest example was p.Pro1816Ser (rs141977229; c.5446C>T), the most frequent variant in the overall dataset, accounting for 967 among 1,613,888 analyzed alleles (AF=5.99×10⁻⁴) and two homozygous individuals. Its distribution was highly skewed toward the Ashkenazi Jewish population (Figure 3B, Supplementary Table 7A), where 470 alleles, including one homozygote, were detected among 29,596 alleles (AF=0.01588); most of the remaining alleles were observed in European non-Finnish individuals, including the second homozygote. Thus, p.Pro1816Ser was a major contributor to the increased cumulative pathogenic AF and prevalence estimate observed in Ashkenazi Jewish individuals. The inclusion of p.Pro1816Ser was supported by its previous report in FV deficiency [Delev et al., 2009] despite having a population-specific frequency >1%. In the study by Delev and colleagues, the same amino acid substitution (legacy name p.Pro1788Ser) was identified in a heterozygous patient with subclinical FV deficiency and FV coagulant activity of 47% (normal range 70-150%). The authors classified it among proline-residue mutations, suggesting a potential conformational effect on FV, and reported deleterious predictions by SIFT and PolyPhen.

**Figure 3.**
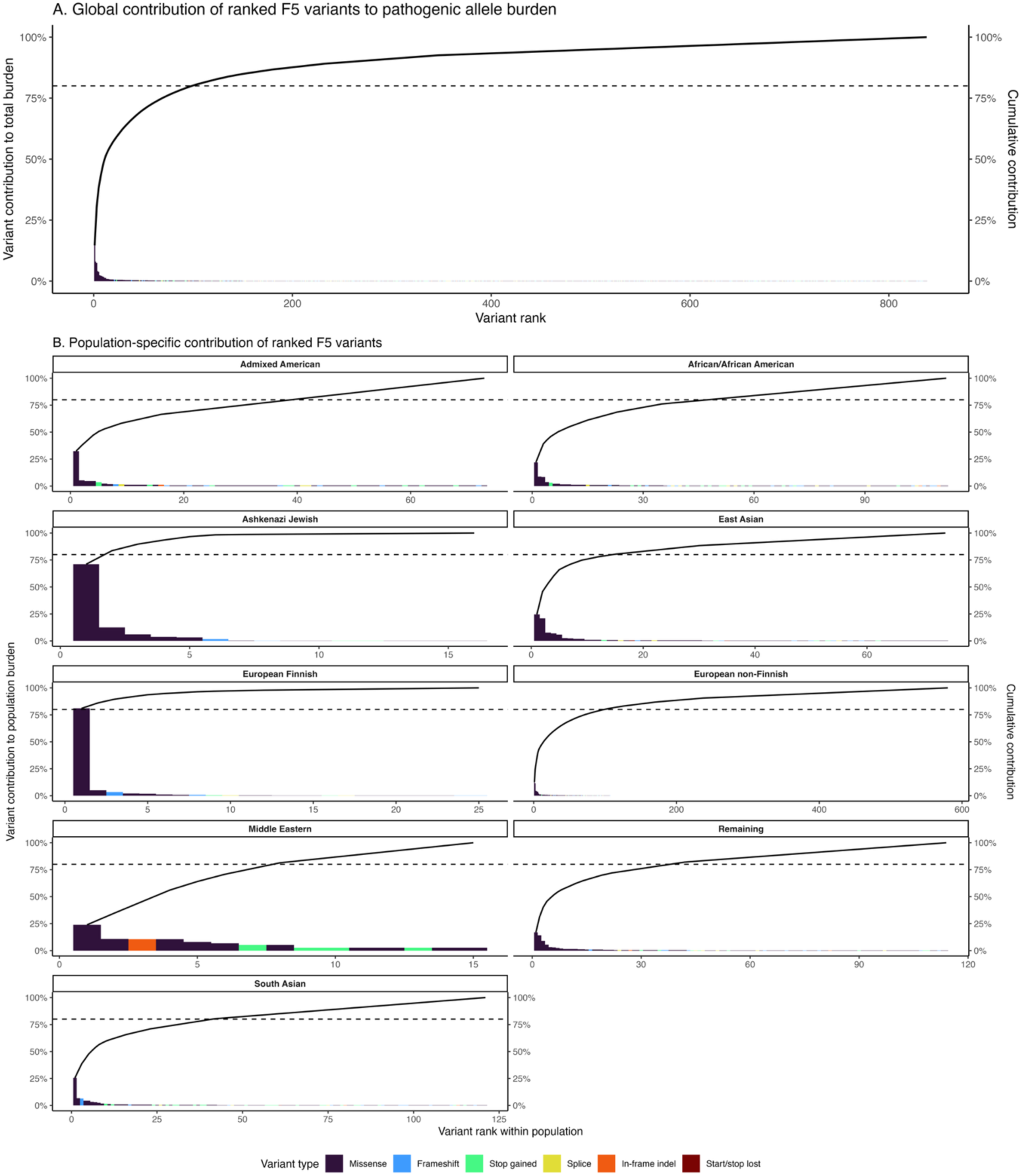
Contribution of *F5* variants to allele burden in gnomAD. **A)** Pareto plot showing the global contribution of the 846 potentially pathogenic *F5* variants included in the custom dataset. Variants were ranked according to their normalized allele frequency (*AF*/Σ*AF*) in gnomAD. Bars indicate the relative contribution of each variant to the overall pathogenic allele burden and are colored by variant type; the black line shows the cumulative contribution. The dashed line indicates 80% of the cumulative burden. **B)** Pareto plots showing the population-specific contribution of ranked potentially pathogenic *F5* variants across gnomAD genetic ancestry groups. Within each population, variants were ranked by population-specific normalized allele frequency.

To quantify the impact of this recurrent allele on genetic prevalence estimates, we repeated the GeniE analysis after excluding p.Pro1816Ser from the custom variant set. Its removal reduced the overall estimated prevalence from 19 to 14 per million, with a corresponding decrease in cumulative carrier frequency from 1/116 to 1/135 (Table 3). The effect was most pronounced in the Ashkenazi Jewish population, where the estimated prevalence dropped from 51.2 to 4.5 per 100,000 individuals and the cumulative carrier frequency decreased from 1/23 to 1/75. More modest reductions were observed in European non-Finnish individuals, from 10.8 to 8.6 per million.

Other recurrent variants also contributed to population-specific estimates. Among them, p.Arg341Cys, p.His175Arg, and p.Pro189Leu were preferentially represented in Finnish, South/East Asian, and African/African American population, respectively (Supplementary Table 7A). Notably, these recurrent alleles had all been previously reported as causative of FV deficiency in HGMD (reference IDs: CM2024781, CM146250, CM1915796), supporting their retention in the custom bleeding-only dataset.

### RGC-based re-estimation supports an increased genetic prevalence of FV deficiency

To validate and extend the gnomAD-based prevalence estimates of FV deficiency obtained from the gnomAD database, we applied our computational pipeline, implemented in R (Supplementary Code), to the RGC population sequencing dataset. This cohort comprises exome sequencing data from a large set of unrelated individuals, partially overlapping with gnomAD, and offers improved representation of non-European ancestries (Table 1) [Sun et al., 2024]. Importantly, our approach provides a methodological recalculation of FV deficiency prevalence without reliance on the GeniE framework, allowing for a second, reproducible assessment of genetic risk in a second population-scale dataset. Missense variants were classified according to the *F5*-specific pipeline described above.

The RGC *F5* mutational spectrum comprised 703 distinct potentially pathogenic variants, of which 492 shared with the gnomAD dataset (Figure 4A and Supplementary Table 5), confirming a marked allelic heterogeneity and a substantial contribution of both LoF and missense alleles. Missense substitutions represented the largest variant class (∼66%) and showed marked clustering within the C-terminal portion of the protein (residues 1600-2221), consistent with strong functional constraint in this region. Protein-truncating variants were also frequent and included frameshift mutations (∼12%) and nonsense variants (∼13%), and were distributed across the entire length of the gene. Canonical splice-site alterations accounted for approximately 5% of variants, while the remaining rare events consisted of in-frame indels and start- or stop-lost mutations (Table 2). The overall distribution of variant classes closely mirrored that reported in gnomAD, supporting the consistency of the observed mutational spectrum (χ²=2.13, P=0.71). In addition, a strong correlation was observed when comparing the AF of the 492 variants shared between the two datasets (Spearman’s ρ=0.80, P= 7.2×10⁻^113^; Pearson’s r=0.90, P=7.9×10⁻^181^; Figure 4B).

**Figure 4.**
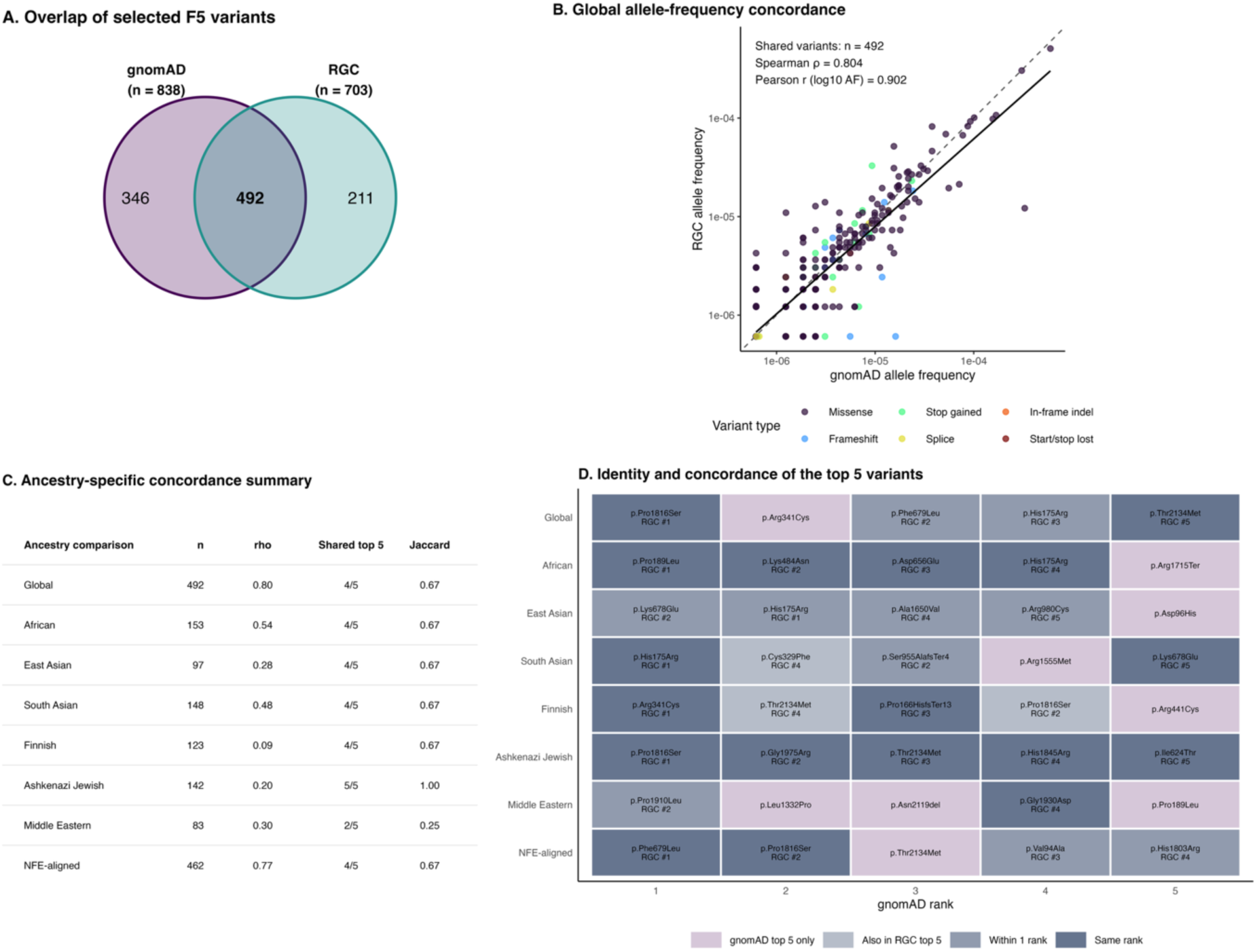
Cross-dataset validation of potentially pathogenic *F5* variants in gnomAD and RGC Million Exome datasets. **A)** Overlap between variants meeting the pathogenicity-selection criteria in the gnomAD discovery dataset and the RGC validation dataset. Variants were matched using chromosome, genomic position, reference allele, and alternate allele. **B)** Correlation between global AF in gnomAD and RGC for variants observed in both datasets. Axes are logarithmically scaled; the dashed line represents the line of identity and the solid line the fitted linear regression. Spearman correlation was calculated using untransformed AF, whereas Pearson correlation was calculated after log10 transformation. **C)** Summary of ancestry-specific concordance between the two resources. Correlations were calculated among shared variants with a non-zero AF in at least one dataset for the ancestry comparison considered. The table reports the number of informative variants, Spearman correlation coefficient, number of variants shared between the independently ranked top-five lists, and the corresponding Jaccard index. **D)** Identity and rank concordance of the five highest-ranked gnomAD variants in each ancestry group. Cells show the amino acid change of each gnomAD-ranked variant. Pale purple cells indicate variants found only in the gnomAD top five, while blue-gray cells indicate variants also present among the independently ranked RGC top five. Increasing color intensity indicates closer agreement between gnomAD and RGC ranks, with darker color denoting identical rank in the two datasets. The corresponding RGC rank is reported within concordant cells. The NFE-aligned comparison contrasts gnomAD non-Finnish Europeans with the derived RGC European non-Finnish/non-Ashkenazi group.

Across the selected potentially pathogenic *F5* variants, the cumulative pathogenic AF was 0.0034. Under an autosomal recessive model assuming Hardy-Weinberg equilibrium, this corresponded to an expected genetic prevalence of 11.8 per million individuals (i.e., 1 in 84,897 individuals, with an estimated carrier frequency of 1/146) (Supplementary Table 8). Consistent with the discovery dataset, p.Pro1816Ser remained the principal single variant driving estimated genetic prevalence also within the RGC dataset (accounting for 834 among 1,643,956 analyzed alleles; AF=5.07×10⁻⁴; Supplementary Table 7B). Thus, the RGC analysis supported a genetic prevalence estimate above the historically reported value and within the same order of magnitude as the gnomAD-based estimates.

We next calculated RGC population-stratified genetic prevalence estimates. Because ancestry-specific AC and AN in RGC are provided as probabilistic, non-integer estimates, these values were used as reported, without rounding, for AF calculation. We first focused on RGC ancestry groups corresponding to the gnomAD groups used in the discovery analysis (Supplementary Table 8). These analyses revealed marked variability across ancestry strata, with estimates ranging from 8.84 per million in European non-Finnish non-Ashkenazi individuals to 371 per million in Ashkenazi Jewish individuals. Overall, RGC cumulative AF and genetic prevalence estimates were broadly consistent with gnomAD-derived estimates (Supplementary Figure 1 and 2), including the Ashkenazi Jewish population, in which we again observed the highest estimate, consistent with the enrichment of p.Pro1816Ser in this ancestry group. In an exploratory comparison across matched ancestry groups, RGC and gnomAD prevalence estimates showed strong concordance (Spearman’s ρ=0.89, P=0.019; Pearson’s r=0.99, P=14×10⁻^5^).

The broader ancestry representation of RGC also enabled exploration of population strata that are often underrepresented in rare-disease genomic studies (e.g., Africans, Indigenous Americans, Middle Eastern), although these estimates require cautious interpretation because they may be strongly influenced by recurrent alleles enriched in specific groups (Figure 4C, D, and Supplementary Table 8). This point is further illustrated by the top-variant concordance analysis (Figure 4D). While several ancestry groups showed substantial overlap between the five highest-ranking gnomAD and RGC variants, concordance was lower in the Middle Eastern comparison, where only two of the five top-ranked variants were shared between datasets (Jaccard index=0.25). This finding suggests that, in underrepresented ancestry groups, population-specific recurrent alleles and limited sampling can markedly affect variant ranking and, consequently, ancestry-specific genetic prevalence estimates.

## DISCUSSION

In this study, we leveraged population-scale sequencing data to reassess the genetic prevalence of FV deficiency using a disease- and gene-informed *F5* variant selection strategy that captures the broad mutational spectrum reported in affected patients, beyond canonical LoF alleles. By applying this strategy to gnomAD, we obtained an estimated genetic prevalence of approximately 19 individuals per million carrying biallelic *F5* genotypes compatible with FV deficiency, markedly higher than the historically reported clinical prevalence of about 1 per million [Asselta and Peyvandi, 2009].

A key methodological choice of our study was not to rely exclusively on the GeniE-recommended variant dataset for prevalence estimation. Although this default approach provides a conservative estimate and is useful for standardized analyses, it appeared insufficient to capture the known mutational architecture of FV deficiency. In particular, the REVEL threshold implemented in the recommended workflow was too stringent for *F5* missense variants: when benchmarked against our curated set of 69 HGMD/gnomAD-reported FV deficiency-causing missense mutations, only 15 variants were retained, thus missing 54/69 known disease-causing missense alleles (78.3%). In addition, the GeniE-recommended dataset does not fully account for other variant classes that are relevant to FV deficiency. These include SVs, in-frame indels, and other non-canonical potentially pathogenic alleles that are part of the reported mutational spectrum of affected patients [Paraboschi et al., 2020; Bernal et al., 2021; Franchini and Focosi, 2025]. On the other hand, the GeniE-recommended dataset does not discriminate between thrombophilia- and bleeding-predisposing variants. To obtain a more complete estimate, we integrated variant-level pathogenicity prediction with evidence from the known FV deficiency mutational spectrum. This approach allowed us to include high-confidence LoF alleles, SVs, in-frame indels, and missense variants selected using *F5*-specific thresholds. This broader strategy is more consistent with the known allelic heterogeneity of FV deficiency, although it also increases the need for cautious interpretation of incompletely penetrant or variants of uncertain clinical significance.

Despite the broader inclusion criteria adopted in our *F5*-informed workflow, our prevalence estimates may still be conservative. In particular, synonymous and non-canonical intronic variants were not included in the primary variant set, although some of them may alter splicing and contribute to disease [Paraboschi et al., 2019]. Because the pathogenic interpretation of these variants is difficult without RNA or functional evidence, we excluded them from the main prevalence model. However, a SpliceAI-based exploratory analysis of gnomAD *F5* variants identified 13 intronic variants with a predicted splice-altering effect above the 0.5 threshold (Supplementary Table 9). These findings indicate that additional splice-disrupting alleles may exist in the general population and could modestly increase the estimated genetic burden of FV deficiency if experimentally confirmed. Several additional factors may also contribute to an underestimation. First, population-scale datasets may incompletely capture structural variants, complex rearrangements, and small indels. Second, regulatory variants were not included, although they may affect *F5* expression. Third, some pathogenic missense variants may have been missed because in-silico predictors do not fully capture functional mechanisms relevant to FV, including impaired secretion, altered stability, or disrupted cofactor activity. Finally, incomplete representation of ultra-rare private alleles and poorly represented ancestries in gnomAD/RGC may further limit the sensitivity of population-based prevalence estimates.

Conversely, our broader variant set may overestimate the prevalence of clinically manifest FV deficiency if some recurrent missense alleles have low penetrance, act primarily as quantitative modifiers of FV levels, or have been incorrectly classified as disease-causing in historical databases. Therefore, the estimates reported here should be interpreted as genetic prevalence estimates for biallelic *F5* genotypes compatible with FV deficiency, including mild or subclinical forms, rather than as direct estimates of symptomatic disease prevalence. This distinction is particularly relevant for FV deficiency, a disorder characterized by wide clinical heterogeneity, incomplete genotype-phenotype correlation, and individuals with mild or borderline reductions in FV coagulant activity who may remain undiagnosed [Asselta and Peyvandi, 2009; Franchini and Focosi, 2025]. Thus, the discrepancy between genetic and clinical prevalence may reflect not only variant-interpretation uncertainty but also underdiagnosis of mild biochemical deficiency in the general population.

The impact of a recurrent allele on prevalence estimates was exemplified by p.Pro1816Ser, a frequent missense variant identified in both the gnomAD and RGC datasets. The interpretation of this allele warrants particular attention given its marked influence on ancestry-specific burden, most notably within the Ashkenazi Jewish population. Several lines of evidence support its possible relevance to FV deficiency: it was reported in a patient with reduced FV activity by Delev and colleagues [2009], affects a proline residue within the FV light chain, and is predicted to be potentially deleterious by several conventional in-silico tools. In our dataset, CADD and PolyPhen supported a possible functional impact, whereas AlphaMissense assigned a low pathogenicity score, indicating discordant computational evidence. This ambiguity is mirrored by ClinVar, where p.Pro1816Ser has conflicting interpretations across submitted records, ranging from benign to uncertain significance in FV deficiency- and thrombophilia-related contexts. The relatively high population frequency of p.Pro1816Ser, together with the presence of homozygous individuals in gnomAD, argues against a fully penetrant severe FV-deficiency allele. However, this does not exclude a contribution to mild or subclinical presentation, for example through a modest quantitative effect on FV activity. The marked enrichment of p.Pro1816Ser in Ashkenazi Jewish individuals further raises the possibility that this allele represents a population-enriched, potentially founder variant with low penetrance. Expanding these considerations to recurrent missense alleles that can inflate prevalence estimates, we assessed the 30 highest-contributing variants (Supplementary Table 7) using complementary structural and proteomics-informed approaches. Twenty-five were predicted to be damaging by at least one method, and six showed convergent evidence of destabilizing and deleterious effects (Supplementary Results and Supplementary Figure 3). These findings again suggest that some recurrent alleles contribute to FV deficiency at least through partial, potentially hypomorphic effects. Additional genotype-phenotype data from carriers of these recurrent alleles, particularly homozygotes, will be required to establish whether they behave as a mild FV-lowering alleles, context-dependent modifiers, or largely benign population variants.

Our results also emphasize the importance of incorporating gene-specific knowledge into the interpretation of large-scale population data. For *F5*, this includes awareness of the dual procoagulant and anticoagulant functions of FV [Asselta et al., 2006; Vos, 2006], the existence of common variants with thrombotic effects such as FV Leiden that must be excluded from bleeding-oriented models [Bertina et al., 1994], the mild FV-lowering effect of the HR2 haplotype [de Visser et al., 2000; Yamazaki et al., 2000; Paraboschi et al., 2020], and the specific mutational pattern of the B domain [Paraboschi et al., 2020], where missense variation requires cautious interpretation. Similarly, some premature termination codon-introducing variants may occur in regions predicted to escape nonsense-mediated decay, such as the extreme C-terminal portion of the protein [Iha et al., 2025]. Although such variants were retained when consistent with known disease-causing alleles, including the reported p.Lys2176Ter variant [Saes et al., 2019], their actual impact on FV expression and activity will require functional validation.

Overall, our study supports a model in which the genetic burden of FV deficiency is higher than previously appreciated, but distributed across a continuum of variant effects. Highly penetrant LoF genotypes likely account for the most severe and clinically recognizable cases, whereas recurrent missense or non-canonical alleles may contribute to milder, subclinical, or incompletely penetrant forms. This continuum provides a plausible explanation for the gap between genetic and clinically recognized prevalence and highlights the need to functionally test recurrent or clinically ambiguous *F5* variants in model systems assessing FV expression, secretion, stability, and coagulant activity.

## Data Availability

All data produced in the present work are contained in the manuscript and supplementary materials.

## Acknowledgements

Funded by the European Union -Next Generation EU -project ID PNRR-MR1-2022-12376583-Asselta-Policlin-ICH-CUP:E23C22000970006.

## Authorship contributions

G.S. and R.A. conceived the study. G.S., R.A., N.Z. and A.C. contributed to study design, data interpretation, and critical discussion of the results. G.S. performed data collection, variant annotation, and bioinformatic filtering. G.S. and R.A. performed prevalence analyses. G.S. and R.A. wrote the first draft of the manuscript. All authors critically revised the manuscript and approved the final version.

## Declaration of generative AI and AI-assisted technologies in the writing process

During the preparation of this work the authors used ChatGPT (GPT-5.5 Thinking, OpenAI) and Gemini 1.5 Pro (Google) tools to improve language and readability. After using these tools, the authors reviewed and edited the content as needed and take full responsibility for the content of the publication.

## REFERENCES

1. Duga S, Asselta R, Tenchini ML. Coagulation factor V. Int J Biochem Cell Biol. 2004 Aug;36(8):1393–9. doi: 10.1016/j.biocel.2003.08.002. PMID: 15147718.

2. Troisi R, Balasco N, Autiero I, Sica F, Vitagliano L. New insight into the traditional model of the coagulation cascade and its regulation: illustrated review of a three-dimensional view. Res Pract Thromb Haemost. 2023 Aug 7;7(6):102160. doi: 10.1016/j.rpth.2023.102160. PMID: 37727847; PMCID: PMC10506138.

3. Dahlbäck B. Pro- and anticoagulant properties of factor V in pathogenesis of thrombosis and bleeding disorders. Int J Lab Hematol. 2016 May;38 Suppl 1:4–11. doi: 10.1111/ijlh.12508. Epub 2016 May 9. PMID: 27161771.

4. Mohapatra AK, Todaro AM, Castoldi E. Factor V variants in bleeding and thrombosis. Res Pract Thromb Haemost. 2024 Jan 26;8(1):102330. doi: 10.1016/j.rpth.2024.102330. PMID: 38404937; PMCID: PMC10883835.

5. Paraboschi EM, Menegatti M, Rimoldi V, Borhany M, Abdelwahab M, Gemmati D, Peyvandi F, Duga S, Asselta R. Profiling the mutational landscape of coagulation factor V deficiency. Haematologica. 2020 Apr;105(4):e180–e185. doi: 10.3324/haematol.2019.232587. Epub 2019 Aug 8. PMID: 31399523; PMCID: PMC7109718.

6. Asselta R, Peyvandi F. Factor V deficiency. Semin Thromb Hemost. 2009 Jun;35(4):382-9. doi: 10.1055/s-0029-1225760. Epub 2009 Jul 13. PMID: 19598066.

7. Asselta R, Tenchini ML, Duga S. Inherited defects of coagulation factor V: the hemorrhagic side. J Thromb Haemost. 2006 Jan;4(1):26–34. doi: 10.1111/j.1538-7836.2005.01590.x. PMID: 16409445.

8. Efthymiou C, Print EHT, Simmons A, Perkins SJ. Analysis of 363 Genetic Variants in F5 via an Interactive Web Database Reveals New Insights into FV Deficiency and FV Leiden. TH Open. 2023 Jan 9;7(1):e30–e41. doi: 10.1055/a-1987-5978. PMID: 36751301; PMCID: PMC9829979.

9. Menegatti M, Peyvandi F. Treatment of rare factor deficiencies other than hemophilia. Blood. 2019 Jan 31;133(5):415–424. doi: 10.1182/blood-2018-06-820738. Epub 2018 Dec 17. PMID: 30559262.

10. Pasca S, Franchini M, Mannucci PM. Factor II and Factor V Deficiencies: Current Management, Care Gaps and Call to Action for Therapeutic Advances. Haemophilia. 2026 May-Jun;32(3):600-612. doi: 10.1111/hae.70252. Epub 2026 Mar 2. PMID: 41766564.

11. Peyvandi F, Menegatti M. Treatment of rare factor deficiencies in 2016. Hematology Am Soc Hematol Educ Program. 2016 Dec 2;2016(1):663–669. doi: 10.1182/asheducation-2016.1.663. PMID: 27913544; PMCID: PMC6142507.

12. Salooja N, Martin P, Khair K, Liesner R, Hann I. Severe factor V deficiency and neonatal intracranial haemorrhage: a case report. Haemophilia. 2000 Jan;6(1):44–6. doi: 10.1046/j.1365-2516.2000.00362.x. PMID: 10632741.

13. Heger A, Svae TE, Neisser-Svae A, Jordan S, Behizad M, Römisch J. Biochemical quality of the pharmaceutically licensed plasma OctaplasLG after implementation of a novel prion protein (PrPSc) removal technology and reduction of the solvent/detergent (S/D) process time. Vox Sang. 2009 Oct;97(3):219–25. doi: 10.1111/j.1423-0410.2009.01190.x. Epub 2009 Apr 9. PMID: 19392784.

14. Bulato C, Novembrino C, Anzoletti MB, Spiezia L, Gavasso S, Berbenni C, Tagariello G, Farina C, Nardini I, Campello E, Peyvandi F, Simioni P. "In vitro" correction of the severe factor V deficiency-related coagulopathy by a novel plasma-derived factor V concentrate. Haemophilia. 2018 Jul;24(4):648–656. doi: 10.1111/hae.13465. Epub 2018 Mar 26. PMID: 29578313.

15. Joseph BC, Miyazawa BY, Esmon CT, Cohen MJ, von Drygalski A, Mosnier LO. An engineered activated factor V for the prevention and treatment of acute traumatic coagulopathy and bleeding in mice. Blood Adv. 2022 Feb 8;6(3):959–969. doi: 10.1182/bloodadvances.2021005257. PMID: 34861695; PMCID: PMC8945312.

16. Van Thillo Q, Hermans C. Rebalancing agents in hemophilia: knowns, unknowns, and uncertainties. Haematologica. 2025 Dec 1;110(12):2902–2912. doi: 10.3324/haematol.2025.288245. Epub 2025 Jul 31. PMID: 40820726; PMCID: PMC12666285.

17. Peyvandi F, Di Michele D, Bolton-Maggs PH, Lee CA, Tripodi A, Srivastava A; Project on Consensus Definitions in Rare Bleeeding Disorders of the Factor VIII/Factor IX Scientific and Standardisation Committee of the International Society on Thrombosis and Haemostasis. Classification of rare bleeding disorders (RBDs) based on the association between coagulant factor activity and clinical bleeding severity. J Thromb Haemost. 2012 Sep;10(9):1938–43. doi: 10.1111/j.1538-7836.2012.04844.x. PMID: 22943259.

18. Asselta R, Paraboschi EM, Rimoldi V, Menegatti M, Peyvandi F, Salomon O, Duga S. Exploring the global landscape of genetic variation in coagulation factor XI deficiency. Blood. 2017 Jul 27;130(4):e1–e6. doi: 10.1182/blood-2017-04-780148. Epub 2017 Jun 14. PMID: 28615222.

19. Ziliotto N, Lencioni S, Cirinciani M, Zanardi A, Alessio M, Soldà G, Da Pozzo E, Asselta R, Caricasole A. Functional characterisation of missense ceruloplasmin variants and real-world prevalence assessment of Aceruloplasminemia using population data. EBioMedicine. 2025 Mar;113:105625. doi: 10.1016/j.ebiom.2025.105625. Epub 2025 Mar 4. PMID: 40043514; PMCID: PMC11927744.

20. Seidizadeh O, Cairo A, Oriani C, Peyvandi F. Updated global prevalence and ethnic diversity of von Willebrand disease based on population genetics analysis. Sci Rep. 2026 Jan 20;16(1):5824. doi: 10.1038/s41598-026-36145-6. PMID: 41559284; PMCID: PMC12894688.

21. De Pablo-Moreno JA, Miguel-Batuecas A, de Sancha M, Liras A. The Magic of Proteases: From a Procoagulant and Anticoagulant Factor V to an Equitable Treatment of Its Inherited Deficiency. Int J Mol Sci. 2023 Mar 26;24(7):6243. doi: 10.3390/ijms24076243. PMID: 37047215; PMCID: PMC10093859.

22. Guez J, Goodrich JK, Moldovan MA, Chao KR, Kar P, Panchal R, Wilson MW, Laricchia KM, Rohlicek G, Biba D, Marten D, He Q, Darnowsky PW, Grant R, Weisburd B, Baxter SM, Nadeau J, Lu W, Jahl S, Parsa S, Lamane A, DiTroia S, Fu J, Zhao X, Alarmani E, Tolonen C, Novod S, Bryant S, Stevens C, Chapman SB, Cusick C, Vittal C, Gauthier LD, Goldstein JI, Goldstein D, King D, Poterba T, Tiao G; gnomAD Project Consortium; Tranchero M, Lotter W, MacArthur DG, Brand H, Seplyarskiy V, Koch E, Talkowski ME, Solomonson M, Neale BM, O’Donnell-Luria A, Finucane HK, Sunyaev SR, Daly MJ, Rehm HL, Samocha KE, Karczewski KJ. Integrating 730,947 exome sequences with clinical literature improves gene discovery. medRxiv [Preprint]. 2026 Mar 25:2026.03.23.26349081. doi: 10.64898/2026.03.23.26349081. PMID: 41929314; PMCID: PMC13042128.

23. Sun KY, Bai X, Chen S, Bao S, Zhang C, Kapoor M, Backman J, Joseph T, Maxwell E, Mitra G, Gorovits A, Mansfield A, Boutkov B, Gokhale S, Habegger L, Marcketta A, Locke AE, Ganel L, Hawes A, Kessler MD, Sharma D, Staples J, Bovijn J, Gelfman S, Di Gioia A, Rajagopal VM, Lopez A, Varela JR, Alegre-Díaz J, Berumen J, Tapia-Conyer R, Kuri-Morales P, Torres J, Emberson J, Collins R; Regeneron Genetics Center; RGC-ME Cohort Partners; Cantor M, Thornton T, Kang HM, Overton JD, Shuldiner AR, Cremona ML, Nafde M, Baras A, Abecasis G, Marchini J, Reid JG, Salerno W, Balasubramanian S. A deep catalogue of protein-coding variation in 983,578 individuals. Nature. 2024 Jul;631(8021):583-592. doi: 10.1038/s41586-024-07556-0. Epub 2024 May 20. doi: 10.1038/s41586-024-08571-x. PMID: 38768635; PMCID: PMC11254753.

24. Rentzsch P, Witten D, Cooper GM, Shendure J, Kircher M. CADD: predicting the deleteriousness of variants throughout the human genome. Nucleic Acids Res. 2019 Jan 8;47(D1):D886–D894. doi: 10.1093/nar/gky1016. PMID: 30371827; PMCID: PMC6323892.

25. Ioannidis NM, Rothstein JH, Pejaver V, Middha S, McDonnell SK, Baheti S, Musolf A, Li Q, Holzinger E, Karyadi D, Cannon-Albright LA, Teerlink CC, Stanford JL, Isaacs WB, Xu J, Cooney KA, Lange EM, Schleutker J, Carpten JD, Powell IJ, Cussenot O, Cancel-Tassin G, Giles GG, MacInnis RJ, Maier C, Hsieh CL, Wiklund F, Catalona WJ, Foulkes WD, Mandal D, Eeles RA, Kote-Jarai Z, Bustamante CD, Schaid DJ, Hastie T, Ostrander EA, Bailey-Wilson JE, Radivojac P, Thibodeau SN, Whittemore AS, Sieh W. REVEL: An Ensemble Method for Predicting the Pathogenicity of Rare Missense Variants. Am J Hum Genet. 2016 Oct 6;99(4):877–885. doi: 10.1016/j.ajhg.2016.08.016. Epub 2016 Sep 22. PMID: 27666373; PMCID: PMC5065685.

26. Cheng J, Novati G, Pan J, Bycroft C, Žemgulytė A, Applebaum T, Pritzel A, Wong LH, Zielinski M, Sargeant T, Schneider RG, Senior AW, Jumper J, Hassabis D, Kohli P, Avsec Ž. Accurate proteome-wide missense variant effect prediction with AlphaMissense. Science. 2023 Sep 22;381(6664):eadg7492. doi: 10.1126/science.adg7492. Epub 2023 Sep 22. PMID: 37733863.

27. Pejaver V, Byrne AB, Feng BJ, Pagel KA, Mooney SD, Karchin R, O’Donnell-Luria A, Harrison SM, Tavtigian SV, Greenblatt MS, Biesecker LG, Radivojac P, Brenner SE; ClinGen Sequence Variant Interpretation Working Group. Calibration of computational tools for missense variant pathogenicity classification and ClinGen recommendations for PP3/BP4 criteria. Am J Hum Genet. 2022 Dec 1;109(12):2163-2177. doi: 10.1016/j.ajhg.2022.10.013. Epub 2022 Nov 21. PMID: 36413997; PMCID: PMC9748256.

28. Jumper J, Evans R, Pritzel A, Green T, Figurnov M, Ronneberger O, Tunyasuvunakool K, Bates R, Žídek A, Potapenko A, Bridgland A, Meyer C, Kohl SAA, Ballard AJ, Cowie A, Romera-Paredes B, Nikolov S, Jain R, Adler J, Back T, Petersen S, Reiman D, Clancy E, Zielinski M, Steinegger M, Pacholska M, Berghammer T, Bodenstein S, Silver D, Vinyals O, Senior AW, Kavukcuoglu K, Kohli P, Hassabis D. Highly accurate protein structure prediction with AlphaFold. Nature. 2021 Aug;596(7873):583–589. doi: 10.1038/s41586-021-03819-2. Epub 2021 Jul 15. PMID: 34265844; PMCID: PMC8371605.

29. Danecek P, Bonfield JK, Liddle J, Marshall J, Ohan V, Pollard MO, Whitwham A, Keane T, McCarthy SA, Davies RM, Li H. Twelve years of SAMtools and BCFtools. Gigascience. 2021 Feb 16;10(2):giab008. doi: 10.1093/gigascience/giab008. PMID: 33590861; PMCID: PMC7931819.

30. Fairley S, Lowy-Gallego E, Perry E, Flicek P. The International Genome Sample Resource (IGSR) collection of open human genomic variation resources. Nucleic Acids Res. 2020 Jan 8;48(D1):D941-D947. doi: 10.1093/nar/gkz836. PMID: 31584097; PMCID: PMC6943028.

31. Baxter SM, Singer-Berk M, Glaze C, Russell K, Grant RH, Groopman E, Lee J, Watts N, Wood JC, Wilson M, Rare As One Network, Rehm HL, O’Donnell-Luria A. The power of partnership: Democratizing genetic prevalence to empower patient advocacy. medRxiv. [Pre-print]. 2026 Mar 31:2026.03.30.26349539. doi:10.64898/2026.03.30.26349539.

32. R Core Team (2023). R: A language and environment for statistical computing. R Foundation for Statistical Computing, Vienna, Austria. URL https://www.R-project.org/.

33. Wickham H. ggplot2: Elegant Graphics for Data Analysis. New York: Springer-Verlag; 2016. ISBN: 978-3-319-24277-4. URL https://ggplot2.tidyverse.org

34. Ruben EA, Rau MJ, Fitzpatrick JAJ, Di Cera E. Cryo-EM structures of human coagulation factors V and Va. Blood. 2021 Jun 3;137(22):3137–3144. doi: 10.1182/blood.2021010684.

35. Delev D, Pavlova A, Heinz S, Seifried E, Oldenburg J. Factor 5 mutation profile in German patients with homozygous and heterozygous factor V deficiency. Haemophilia. 2009 Sep;15(5):1143–53. doi: 10.1111/j.1365-2516.2009.02048.x. Epub 2009 May 26. PMID: 19486170.

36. Bernal S, Pelaez I, Alias L, Baena M, De Pablo-Moreno JA, Serrano LJ, Camero MD, Tizzano EF, Berrueco R, Liras A. High Mutational Heterogeneity, and New Mutations in the Human Coagulation Factor V Gene. Future Perspectives for Factor V Deficiency Using Recombinant and Advanced Therapies. Int J Mol Sci. 2021 Sep 8;22(18):9705. doi: 10.3390/ijms22189705. PMID: 34575869; PMCID: PMC8465496.

37. Franchini M, Focosi D. Clinical, Laboratory, and Molecular Aspects of Factor V Deficiency. Semin Thromb Hemost. 2025 Mar;51(2):111–115. doi: 10.1055/s-0044-1789021. Epub 2024 Aug 27. PMID: 39191405.

38. Paraboschi EM, Menegatti M, Peyvandi F, Duga S, Asselta R. Understanding the Impact of Aberrant Splicing in Coagulation Factor V Deficiency. Int J Mol Sci. 2019 Feb 20;20(4):910. doi: 10.3390/ijms20040910. PMID: 30791524; PMCID: PMC6412230.

39. de Visser MC, Guasch JF, Kamphuisen PW, Vos HL, Rosendaal FR, Bertina RM. The HR2 haplotype of factor V: effects on factor V levels, normalized activated protein C sensitivity ratios and the risk of venous thrombosis. Thromb Haemost. 2000 Apr;83(4):577–82. PMID: 10780320.

40. Yamazaki T, Nicolaes GA, Sørensen KW, Dahlbäck B. Molecular basis of quantitative factor V deficiency associated with factor V R2 haplotype. Blood. 2002 Oct 1;100(7):2515–21. doi: 10.1182/blood.V100.7.2515. PMID: 12239164.

41. Vos HL. Inherited defects of coagulation Factor V: the thrombotic side. J Thromb Haemost. 2006 Jan;4(1):35–40. doi: 10.1111/j.1538-7836.2005.01572.x. Epub 2005 Oct 25. PMID: 16246256.

42. Bertina RM, Koeleman BP, Koster T, Rosendaal FR, Dirven RJ, de Ronde H, van der Velden PA, Reitsma PH. Mutation in blood coagulation factor V associated with resistance to activated protein C. Nature. 1994 May 5;369(6475):64–7. doi: 10.1038/369064a0. PMID: 8164741.

43. Iha H, Kikutake C, Suyama M. Integrative and accurate annotations enhance current nonsense-mediated mRNA decay rules. Nucleic Acids Res. 2025 Nov 26;53(22):gkaf1306. doi: 10.1093/nar/gkaf1306. PMID: 41325772; PMCID: PMC12668785.

44. Saes JL, Simons A, de Munnik SA, Nijziel MR, Blijlevens NMA, Jongmans MC, van der Reijden BA, Smit Y, Brons PP, van Heerde WL, Schols SEM. Whole exome sequencing in the diagnostic workup of patients with a bleeding diathesis. Haemophilia. 2019 Jan;25(1):127–135. doi: 10.1111/hae.13638. Epub 2018 Nov 15. PMID: 30431218.

