## Supplementary material for "Real-world genetic prevalence estimates of Factor V deficiency using large-scale genomic data"


#### Content


- **Supplementary Note**
- **Supplementary Code 1:** R script for estimating the genetic prevalence of FV deficiency
- **Supplementary Code 2.** R script for estimating the genetic prevalence of FV deficiency by population.
- **Supplementary Methods**
- **Supplementary Results**
- **Supplementary References**
- **Supplementary Figure 1:** Population burden of potentially pathogenic F5 variants across RGC ancestry groups.
- **Supplementary Figure 2:** Contribution of potentially pathogenic F5 variants to predicted pathogenic allele burden in the RGC Million Exome dataset.
- **Supplementary figure 3:** Proteomics-informed and structure-based predictions for the 30 selected F5 missense variants.
- **Supplementary Table 1:** Definition of a gene-specific threshold for pathogenicity prediction for missense variants
- **Supplementary Table 2:** Known *F5* thrombotic variants annotated in gnomAD
- **Supplementary Table 3:** Rare *F5* variants with higher frequency (≥1%) in specific populations/ancestries
- **Supplementary Table 4:** Discovery dataset of potentially pathogenic *F5* variants (gnomAD v.4.1)
- **Supplementary Table 5:** Validation dataset of potentially pathogenic *F5* variants (RGC Million Exome Variant Browser)
- **Supplementary Table 6:** Comparison of observed and expected homozygous carriers of potentially pathogenic *F5* variants by population.
- **Supplementary Table 7:** Top five variants contributing to the predicted pathogenic allele burden of Factor V deficiency globally and within each gnomAD ancestry group.
- **Supplementary Table 8:** Population-stratified genetic prevalence estimates of FV deficiency in the RGC dataset.


Supplementary tables 1-8 are provided as a separate Excel file.

### Supplementary Note

#### R-based framework for estimating the genetic prevalence of FV deficiency

All prevalence estimates were generated using a custom script developed in the R software environment (v.4.3.2) [R Core Team, 2023], enabling reproducible and transparent calculation of genetic prevalence for autosomal recessive disorders. The script takes as input a tabular dataset in which each row corresponds to a pathogenic or likely pathogenic variant in the *F5* gene and includes allele count (AC), total allele number (AN), and minor allele frequency (MAF). When AF is not provided, the script computes variant-specific allele frequencies as $q_i = AC_i/AN$. Input validation steps ensure that at least one valid frequency measure is available for each variant and that missing values are appropriately handled.

The script aggregates allele frequencies across all pathogenic *F5* variants to derive the cumulative pathogenic allele frequency ($q$), defined as $q = \sum_i q_i$. This approach assumes that pathogenic variants are rare, independent, and in negligible linkage disequilibrium, allowing direct summation of allele frequencies. Under an autosomal recessive inheritance model and assuming Hardy-Weinberg equilibrium, the expected genetic prevalence of FV deficiency is calculated as $q^2$, which reflects the combined probability of homozygous and compound heterozygous pathogenic genotypes. Carrier frequency is estimated as $2q$, under the assumption that $q \ll 1$.

The script outputs multiple prevalence metrics, including the cumulative pathogenic allele frequency, estimated genetic prevalence, carrier frequency, prevalence per million individuals, and the reciprocal prevalence expressed as 1 in N individuals, facilitating direct comparison with epidemiological reports. When ancestry-specific allele frequencies are available, the script can be applied iteratively to population-stratified datasets, enabling estimation of population-specific genetic prevalence.

For RGC ancestry-stratified analyses, allele counts and allele numbers were treated as continuous values, because they represent probabilistic ancestry-assigned expected counts. These values were not rounded before allele-frequency calculation.

#### Quality control and validation procedures

Several quality control (QC) steps were implemented within the R script to ensure the robustness and validity of prevalence estimates.

First, the script performs input integrity checks to verify the presence of required columns (MAF or both AC and AN) and halts execution if insufficient data are provided. Allele frequencies are checked to ensure they fall within the valid range (0-1), and variants with undefined or non-numeric frequency values are excluded from downstream calculations.

Second, internal consistency checks are applied to identify potential data anomalies, such as allele counts exceeding total allele numbers or duplicated variant entries. In cases of duplicated variants, allele frequencies are aggregated to avoid double counting.

Third, summary statistics of individual variant allele frequencies are generated to confirm that the cumulative pathogenic allele frequency is driven by multiple rare variants rather than by a single outlier with disproportionately high frequency; optional warnings are triggered if any single variant contributes a substantial fraction of the total q.

Finally, results generated by the script were cross-validated by manually reproducing calculations on selected subsets of variants and by comparing prevalence estimates obtained using alternative but equivalent formulations (e.g., explicit enumeration of homozygous and compound heterozygous genotype probabilities for a limited number of variants). These QC procedures ensure that prevalence estimates are mathematically consistent, reproducible, and robust to common sources of input error.

### Supplementary Code 1.
### R script for estimating the genetic prevalence of FV deficiency.

```r
############################################################################################
# Title: Genetic prevalence estimation for Factor V deficiency
# Gene: F5
# Inheritance model: Autosomal recessive
# Author: [Giulia Soldà and Rosanna Asselta]
# Description:
#   This script estimates the genetic prevalence and carrier frequency of factor V
#   deficiency by aggregating allele frequencies of pathogenic F5 variants.
#   Prevalence estimates represent genetic prevalence under an autosomal recessive
#   model and Hardy–Weinberg equilibrium assumptions.
############################################################################################

## -----------------------------------------------------------------------------------------
## 1. Load required libraries
## -----------------------------------------------------------------------------------------
# Base R is sufficient; dplyr is optional for population-stratified analyses
# install.packages("dplyr")
library(dplyr)

## -----------------------------------------------------------------------------------------
## 2. Input data
## -----------------------------------------------------------------------------------------
# Expected input: one row per pathogenic variant
# Required columns:
#   - AF (alternative allele frequency)
#   OR
#   - AC (allele count) and AN (allele number)
#
# Optional columns:
#   - variant_id
#   - population

# Example:
# df <- read.table("F5_pathogenic_variants.tsv", header = TRUE, sep = "\t")

## -----------------------------------------------------------------------------------------
## 3. Quality control: input checks
## -----------------------------------------------------------------------------------------
required_cols <- colnames(df)

if (!("AF" %in% required_cols)) {
  if (!all(c("AC", "AN") %in% required_cols)) {
    stop("Input data must contain either 'AF' or both 'AC' and 'AN' columns.")
  }
}

## Remove rows with missing values
df <- df %>% filter(if_any(everything(), ~ !is.na(.)))

## -----------------------------------------------------------------------------------------
## 4. Compute allele frequencies
## -----------------------------------------------------------------------------------------
if (!("AF" %in% colnames(df))) {
  df <- df %>%
    mutate(AF = AC / AN)
}

## QC: allele frequency range check
if (any(df$AF < 0 | df$AF > 1)) {
  stop("One or more allele frequencies are outside the valid range (0–1).")
}

## QC: check for AC > AN
if (all(c("AC", "AN") %in% colnames(df))) {
  if (any(df$AC > df$AN)) {
    stop("Allele count (AC) exceeds allele number (AN) for one or more variants.")
  }
}

## -----------------------------------------------------------------------------------------
## 5. Handle duplicated variants
## -----------------------------------------------------------------------------------------
```

```r
if ("variant_id" %in% colnames(df)) {
  df <- df %>%
    group_by(variant_id) %>%
    summarise(AF = sum(AF), .groups = "drop")
}

## -----------------------------------------------------------------------------------------
## 6. Cumulative pathogenic allele frequency
## -----------------------------------------------------------------------------------------
# q = sum of allele frequencies across all pathogenic variants
q <- sum(df$AF)

## -----------------------------------------------------------------------------------------
## 7. Genetic prevalence estimation
## -----------------------------------------------------------------------------------------
# Under Hardy–Weinberg equilibrium:
#   Prevalence = q^2
#   Carrier frequency ≈ 2q (q << 1)

genetic_prevalence <- q^2
carrier_frequency  <- 2 * q

## -----------------------------------------------------------------------------------------
## 8. Output summary
## -----------------------------------------------------------------------------------------
results <- data.frame(
  cumulative_pathogenic_allele_frequency = q,
  genetic_prevalence = genetic_prevalence,
  carrier_frequency = carrier_frequency,
  prevalence_per_million = genetic_prevalence * 1e6,
  prevalence_1_in_N = 1 / genetic_prevalence
)

print(results)

## -----------------------------------------------------------------------------------------
## 9. Optional: population-stratified analysis
## -----------------------------------------------------------------------------------------
if ("population" %in% colnames(df)) {

  results_by_population <- df %>%
    group_by(population) %>%
    summarise(
      q = sum(AF),
      genetic_prevalence = q^2,
      carrier_frequency = 2 * q,
      prevalence_per_million = genetic_prevalence * 1e6,
      prevalence_1_in_N = 1 / genetic_prevalence,
      .groups = "drop"
    )

  print(results_by_population)
}
```

#### Supplementary Code 2.<br>R script for estimating the genetic prevalence of FV deficiency by population.

```r
############################################################################################
# Title: Population-stratified genetic prevalence estimation for Factor V deficiency
# Gene: F5
# Inheritance model: Autosomal recessive
# Author: [Giulia Soldà and Rosanna Asselta]
# Description:
# This script estimates the genetic prevalence and carrier frequency of factor V
# deficiency by aggregating allele frequencies of pathogenic F5 variants within
# each population/subpopulation.
# Prevalence estimates represent genetic prevalence under an autosomal recessive
# model and Hardy-Weinberg equilibrium assumptions.
#
# For RGC ancestry-stratified analyses, allele counts and allele numbers are used
# as provided, including non-integer values, because they represent probabilistic
# ancestry-assigned expected counts.

############################################################################################
```

```r
## -----------------------------------------------------------------------------------------
## 1. Load required libraries
## -----------------------------------------------------------------------------------------
# install.packages("dplyr")
library(dplyr)
## -----------------------------------------------------------------------------------------
## 2. Input data
## -----------------------------------------------------------------------------------------
# Expected input: one row per pathogenic variant per population
# Required columns:
# - variant_id
# - population
# - AC: allele count
# - AN: allele number
#
# Example input format:
# variant_id              population      AC          AN
# 1-169514323-TCA-T       AFR             0.916557    98805.1
# 1-169514323-TCA-T       ASH             0           26467.8
# 1-169514323-TCA-T       EAS             0           30010.6

df <- read.table("F5_RGC_all_population_strata_long_input_simple.tsv",
header = TRUE,
sep = "\t",
stringsAsFactors = FALSE)

## -----------------------------------------------------------------------------------------
## 3. Quality control: input checks
## -----------------------------------------------------------------------------------------

required_cols <- colnames(df)

if (!all(c("variant_id", "population", "AC", "AN") %in% required_cols)) {
stop("Input data must contain 'variant_id', 'population', 'AC', and 'AN' columns.")
}

## Remove rows with missing AC/AN values or invalid AN

df <- df %>%
filter(!is.na(AC), !is.na(AN), AN > 0)

## QC: check for AC > AN

if (any(df$AC > df$AN)) {
stop("Allele count (AC) exceeds allele number (AN) for one or more variants.")
}
## -----------------------------------------------------------------------------------------
## 4. Compute allele frequencies
## -----------------------------------------------------------------------------------------

df <- df %>%
mutate(AF = AC / AN)

## QC: allele frequency range check

if (any(df$AF < 0 | df$AF > 1)) {
stop("One or more allele frequencies are outside the valid range (0-1).")
}
## -----------------------------------------------------------------------------------------
## 5. Population-stratified cumulative pathogenic allele frequency
## -----------------------------------------------------------------------------------------

# q = sum of allele frequencies across all pathogenic variants within each population

results_by_population <- df %>%
group_by(population) %>%
summarise(
cumulative_pathogenic_allele_frequency = sum(AF),
number_of_variants = n_distinct(variant_id),
.groups = "drop"
)
## -----------------------------------------------------------------------------------------
## 6. Genetic prevalence estimation
## -----------------------------------------------------------------------------------------

# Under Hardy-Weinberg equilibrium:
```

```
# Genetic prevalence = q^2
# Carrier frequency ≈ 2q, for rare autosomal recessive conditions

results_by_population <- results_by_population %>%
mutate(
genetic_prevalence = cumulative_pathogenic_allele_frequency^2,
carrier_frequency = 2 * cumulative_pathogenic_allele_frequency,
prevalence_per_million = genetic_prevalence * 1e6,
prevalence_1_in_N = 1 / genetic_prevalence
)
## -----------------------------------------------------------------------------------------
## 7. Output summary
## -----------------------------------------------------------------------------------------

print(results_by_population)

write.table(results_by_population,
"F5_RGC_genetic_prevalence_by_population.tsv",
sep = "\t",
quote = FALSE,
row.names = FALSE)
## -----------------------------------------------------------------------------------------
```

### SUPPLEMENTARY METHODS

#### In-silico structure-based and proteomics-informed mutational analysis

The five most recurrent potentially pathogenic *F5* variants (globally and within each gnomAD/RGC population) were selected for in-silico functional assessment. Their predicted effects on FV and activated FV (FVa) structural stability were evaluated using the cryo-EM structures of human FV and FVa (PDB IDs: 7KVE and 7KXY, respectively) [Ruben et al., 2021] and the DDMut, DUET, DynaMut2, and PoPMuSiC servers [Zhou et al., 2023; Pires et al., 2014; Rodrigues et al., 2021; Dehouck et al., 2011]. Predicted $\Delta\Delta G$ values were interpreted using thresholds of $\geq 0.5$ kcal $mol^{-1}$ for DDMut, DUET, and DynaMut2, and $\geq 1.0$ kcal $mol^{-1}$ for PoPMuSiC, as previously reported [Chen et al., 2020; Ziliotto et al 2025].

Independently, the same missense variants were annotated using the RGC ESM-1b and 1v proteomics-informed scores [Gillies et al., 2025]. These scores were retrieved from the RGC repository [https://github.com/rgcgithub/esm_proteomics] and matched to the variants after harmonization of genomic coordinates, alleles, and protein-transcript positions. The proteomics-informed ESM scores are a rank-based measure ranging from 0 to 1; scores $\geq 0.78$ were classified as likely deleterious, strict; scores $\geq 0.68318$ but $< 0.78$ as likely deleterious; scores $\geq 0.34$ but $< 0.68318$ as intermediate; and scores $< 0.34$ as likely benign. These predictions reflect a model refined using large-scale protein quantitative trait loci (pQTL)-derived proteomic data, rather than variant-specific measurements of circulating FV levels.

### SUPPLEMENTARY RESULTS

#### Proteomics-informed and structure-based predictions for recurrent *F5* variants

Because recurrent alleles can contribute substantially to the cumulative pathogenic allele frequency, and therefore influence genetic prevalence estimates, we further examined the predicted effects of the most recurrent *F5* variants. The five variants with the greatest contribution globally and within each gnomAD and RGC population were selected; after removal of duplicates, this yielded 30 unique variants. Their predicted effects were assessed using two complementary approaches: structural stability predictions for FV and FVa, and proteomics-informed ESM-1b and ESM-1v classifications (Supplementary Figure 3).

The proteomics-informed models identified different-sized subsets as likely deleterious. ESM-1b classified 14 of the 30 variants (46.7%) as likely deleterious, including 8 (26.7%) in the strict category; ESM-1v classified 8 (26.7%) as likely deleterious, including 5 (16.7%) in the strict category. All variants classified as likely deleterious by ESM-1v were also classified as likely deleterious by ESM-1b. Several variants contributing substantially to the estimated burden, including p.Pro1816Ser, p.Val94Ala, and p.Gly1975Arg, were classified as intermediate by both models.

Structural predictions varied across variants, tools, and FV conformational states. The strongest agreement was observed for p.Gly1975Arg, which was predicted to destabilize both FV and FVa by all four tools. p.Phe679Leu and p.Ile624Thr also showed destabilizing predictions from all four tools for FV and three tools for FVa. In contrast, predictions for p.Pro1816Ser were mixed. Some variants could not be assessed in one or both structures because the relevant residues were unresolved or the server did not return a usable score.

Overall, 25 of the 30 variants (83.3%) were classified as likely deleterious by at least one proteomics-informed model or were predicted to destabilize FV or FVa by at least one structural tool. For 6 variants (20.0%), predictions converged across approaches: at least one ESM model classified the variant as likely deleterious, and at least three of the four structural tools predicted destabilization of FV or FVa (Supplementary Figure 3). This predominantly deleterious pattern suggests that many recurrent variants may contribute to reduced FV function, potentially through partial, hypomorphic effects.

### SUPPLEMENTARY REFERENCES


1. R Core Team (2023). R: A language and environment for statistical computing. R Foundation for Statistical Computing, Vienna, Austria. URL https://www.R-project.org/.

2. Ruben EA, Rau MJ, Fitzpatrick JAJ, Di Cera E. Cryo-EM structures of human coagulation factors V and Va. Blood. 2021 Jun 3;137(22):3137-3144. doi: 10.1182/blood.2021010684.

3. Zhou Y, Pan Q, Pires DEV, Rodrigues CHM, Ascher DB. DDMut: predicting effects of mutations on protein stability using deep learning. Nucleic Acids Res. 2023;51(W1):W122–W128.

4. Pires DE, Ascher DB, Blundell TL. DUET: a server for predicting effects of mutations on protein stability using an integrated computational approach. Nucleic Acids Res. 2014;42(Web Server issue):W314–W319.

5. Rodrigues CHM, Pires DEV, Ascher DB. DynaMut2: assessing changes in stability and flexibility upon single and multiple point missense mutations. Protein Sci. 2021;30(1):60-69.

6. Dehouck Y, Kwasigroch JM, Gilis D, Rooman M. PoPMuSiC 2.1: a web server for the estimation of protein stability changes upon mutation and sequence optimality. BMC Bioinf. 2011;12:151.

7. Chen Y, Lu H, Zhang N, Zhu Z, Wang S, Li M. PremPS: Predicting the impact of missense mutations on protein stability. PLoS Comput Biol. 2020 Dec 30;16(12):e1008543. doi: 10.1371/journal.pcbi.1008543. PMID: 33378330; PMCID: PMC7802934.

8. Gillies CE, Mbatchou J, Habegger L, Kessler MD, Bao S, Balasubramanian S, Delaneau O, Kosmicki JA, Willer CJ, Kang HM, Baras A, Reid JG, Marchini J, Abecasis GR, Ghoussaini M. Variant Classification Using Proteomics-Informed Large Language Models Increases Power of Rare Variant Association Studies and Enhances Target Discovery. Genet Epidemiol. 2025 Dec;49(8):e70023. doi: 10.1002/gepi.70023. PMID: 41178319.

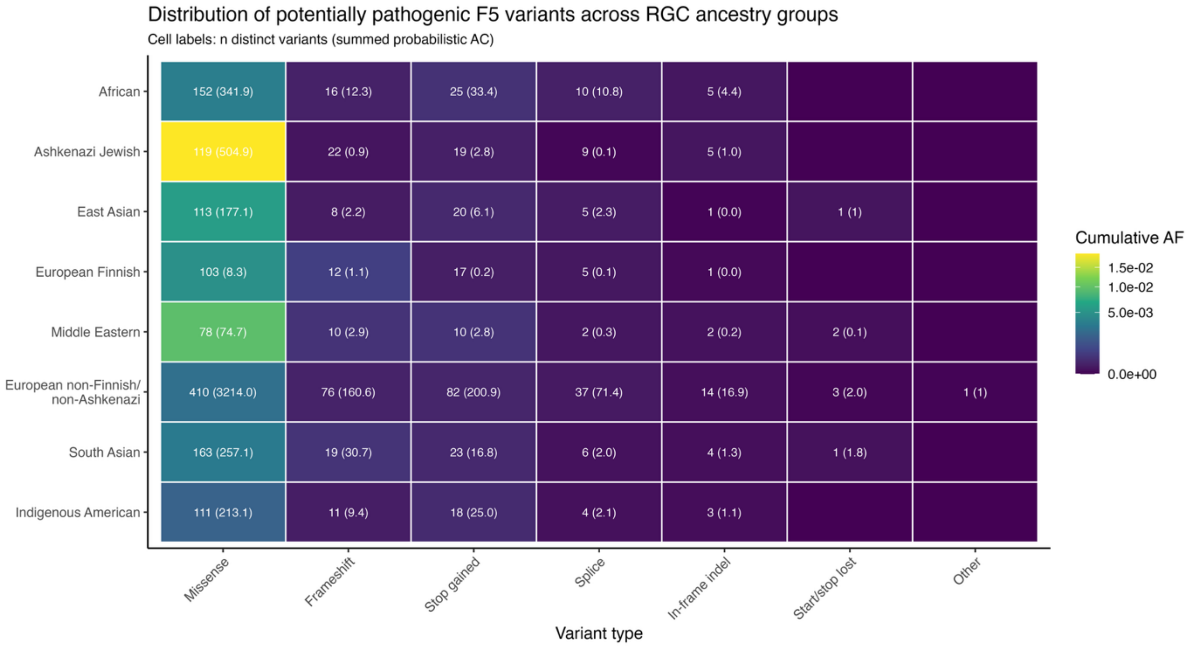


**Supplementary Figure 1. Population burden of potentially pathogenic *F5* variants across RGC ancestry groups.**

Heatmap showing the cumulative AF of potentially pathogenic *F5* variants by ancestry group and mutation type in the RGC Million Exome dataset. Cell color represents the cumulative AF, calculated as the sum of ancestry-specific AF of all variants belonging to each mutation category. Cell labels: variants with probabilistic AC >0 (summed AC). RGC ancestry-specific AC are probabilistic estimates derived from ancestry assignment and were therefore retained without rounding. The Indigenous American ancestry group is shown as an RGC-specific population and has no direct counterpart in gnomAD.

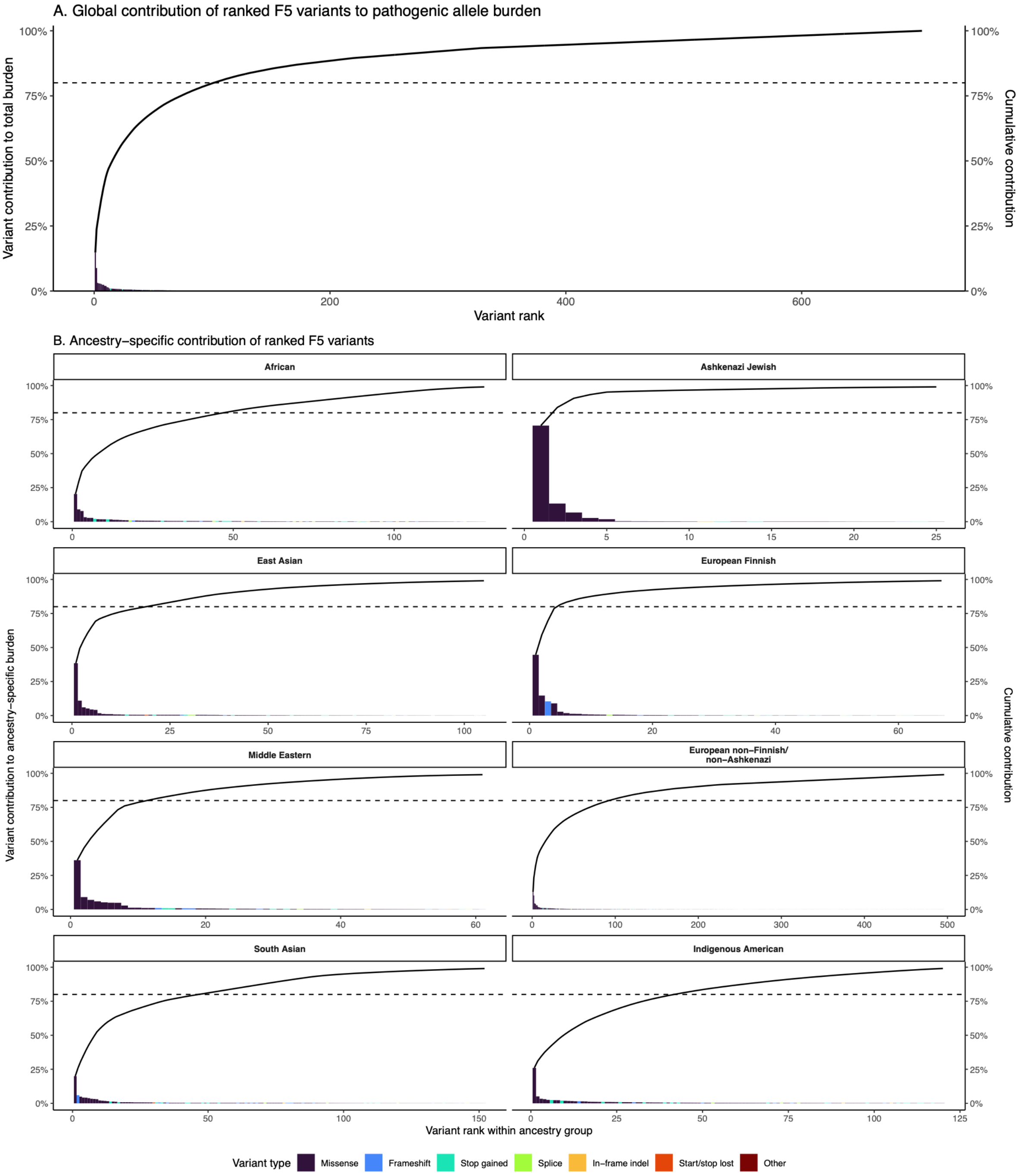


**Supplementary Figure 2. Contribution of potentially pathogenic *F5* variants to predicted pathogenic allele burden in the RGC Million Exome dataset.**

**A)** Global Pareto ranking of the 705 potentially pathogenic *F5* variants identified in the RGC Million Exome dataset. Variants are ranked by decreasing allele frequency, and the height of each bar represents its relative contribution to the cumulative pathogenic allele burden, calculated as the variant allele frequency divided by the sum of allele frequencies of all potentially pathogenic variants. The solid line indicates the cumulative contribution, and the dashed horizontal line marks the 80% threshold. Bars are coloured according to mutation type.

**B)** Equivalent Pareto analyses performed separately for each ancestry group. The Indigenous American (IAM) group is shown as an RGC-specific ancestry category and was not included in cross-database comparisons because no directly corresponding ancestry group is available in gnomAD. Colours indicate mutation type as in panel A.

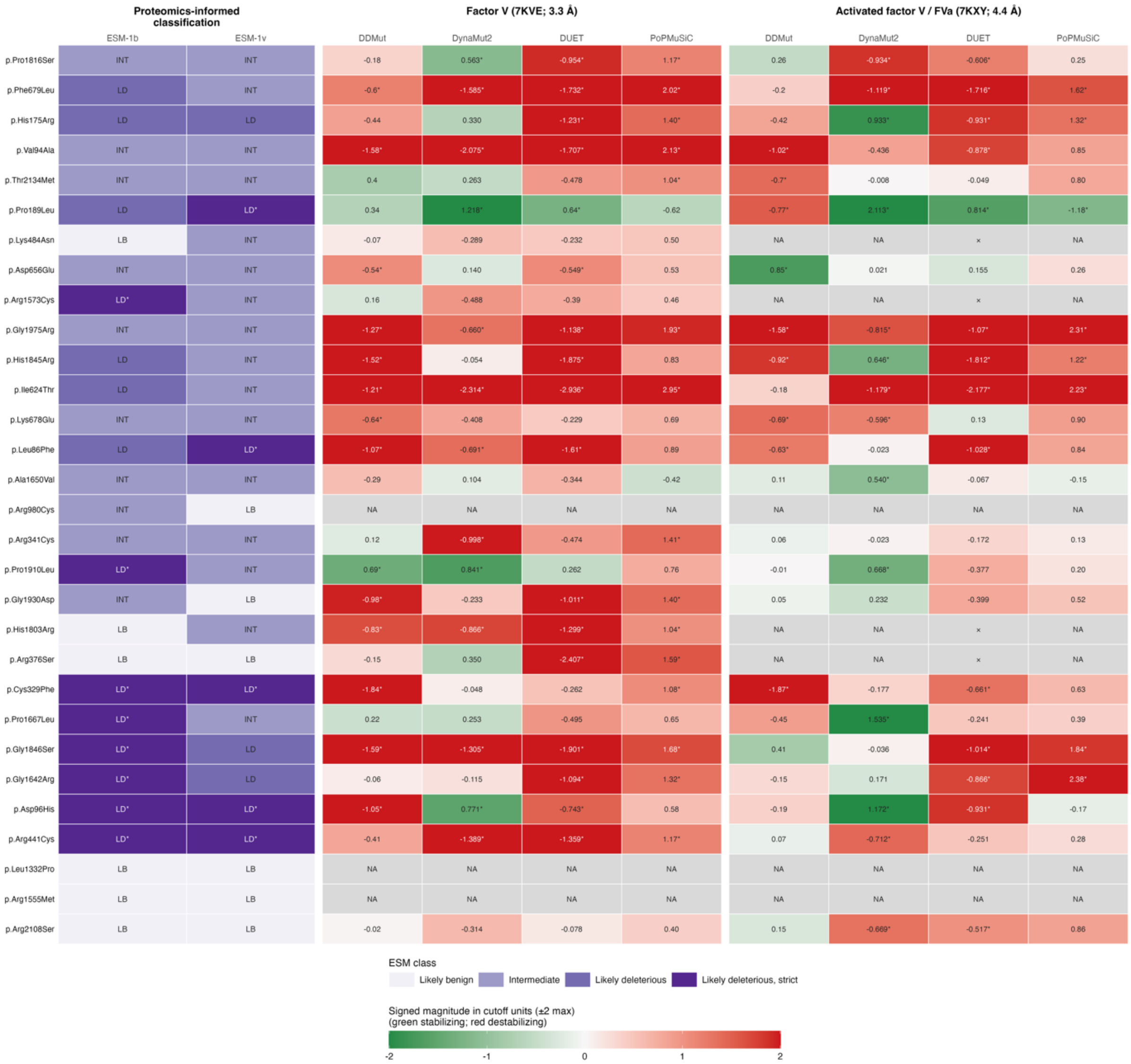

| | Proteomics-informed classification | | Factor V (7KVE; 3.3 Å) | | | | Activated factor V / FVa (7KXY; 4.4 Å) | | | |
|---|---|---|---|---|---|---|---|---|---|---|
| | ESM-1b | ESM-1v | DDMut | DynaMut2 | DUET | PoPMuSiC | DDMut | DynaMut2 | DUET | PoPMuSiC |
| p.Pro1816Ser | INT | INT | -0.18 | 0.563* | -0.954* | 1.17* | 0.26 | -0.934* | -0.606* | 0.25 |
| p.Phe679Leu | LD | INT | -0.6* | -1.585* | -1.732* | 2.02* | -0.2 | -1.119* | -1.716* | 1.62* |
| p.His175Arg | LD | LD | -0.44 | 0.330 | -1.231* | 1.40* | -0.42 | 0.933* | -0.931* | 1.32* |
| p.Val94Ala | INT | INT | -1.58* | -2.075* | -1.707* | 2.13* | -1.02* | -0.436 | -0.878* | 0.85 |
| p.Thr2134Met | INT | INT | 0.4 | 0.263 | -0.478 | 1.04* | -0.7* | -0.008 | -0.049 | 0.80 |
| p.Pro189Leu | LD | LD* | 0.34 | 1.218* | 0.64* | -0.62 | -0.77* | 2.113* | 0.814* | -1.18* |
| p.Lys484Asn | LB | INT | -0.07 | -0.289 | -0.232 | 0.50 | NA | NA | × | NA |
| p.Asp656Glu | INT | INT | -0.54* | 0.140 | -0.549* | 0.53 | 0.85* | 0.021 | 0.155 | 0.26 |
| p.Arg1573Cys | LD* | INT | 0.16 | -0.488 | -0.39 | 0.46 | NA | NA | × | NA |
| p.Gly1975Arg | INT | INT | -1.27* | -0.660* | -1.138* | 1.93* | -1.58* | -0.815* | -1.07* | 2.31* |
| p.His1845Arg | LD | INT | -1.52* | -0.054 | -1.875* | 0.83 | -0.92* | 0.646* | -1.812* | 1.22* |
| p.Ile624Thr | LD | INT | -1.21* | -2.314* | -2.936* | 2.95* | -0.18 | -1.179* | -2.177* | 2.23* |
| p.Lys678Glu | INT | INT | -0.64* | -0.408 | -0.229 | 0.69 | -0.69* | -0.596* | 0.13 | 0.90 |
| p.Leu86Phe | LD | LD* | -1.07* | -0.691* | -1.61* | 0.89 | -0.63* | -0.023 | -1.028* | 0.84 |
| p.Ala1650Val | INT | INT | -0.29 | 0.104 | -0.344 | -0.42 | 0.11 | 0.540* | -0.067 | -0.15 |
| p.Arg980Cys | INT | LB | NA | NA | NA | NA | NA | NA | NA | NA |
| p.Arg341Cys | INT | INT | 0.12 | -0.998* | -0.474 | 1.41* | 0.06 | -0.023 | -0.172 | 0.13 |
| p.Pro1910Leu | LD* | INT | 0.69* | 0.841* | 0.262 | 0.76 | -0.01 | 0.668* | -0.377 | 0.20 |
| p.Gly1930Asp | INT | LB | -0.98* | -0.233 | -1.011* | 1.40* | 0.05 | 0.232 | -0.399 | 0.52 |
| p.His1803Arg | LB | INT | -0.83* | -0.866* | -1.299* | 1.04* | NA | NA | × | NA |
| p.Arg376Ser | LB | LB | -0.15 | 0.350 | -2.407* | 1.59* | NA | NA | × | NA |
| p.Cys329Phe | LD* | LD* | -1.84* | -0.048 | -0.262 | 1.08* | -1.87* | -0.177 | -0.661* | 0.63 |
| p.Pro1667Leu | LD* | INT | 0.22 | 0.253 | -0.495 | 0.65 | -0.45 | 1.535* | -0.241 | 0.39 |
| p.Gly1846Ser | LD* | LD | -1.59* | -1.305* | -1.901* | 1.68* | 0.41 | -0.036 | -1.014* | 1.84* |
| p.Gly1642Arg | LD* | LD | -0.06 | -0.115 | -1.094* | 1.32* | -0.15 | 0.171 | -0.866* | 2.38* |
| p.Asp96His | LD* | LD* | -1.05* | 0.771* | -0.743* | 0.58 | -0.19 | 1.172* | -0.931* | -0.17 |
| p.Arg441Cys | LD* | LD* | -0.41 | -1.389* | -1.359* | 1.17* | 0.07 | -0.712* | -0.251 | 0.28 |
| p.Leu1332Pro | LB | LB | NA | NA | NA | NA | NA | NA | NA | NA |
| p.Arg1555Met | LB | LB | NA | NA | NA | NA | NA | NA | NA | NA |
| p.Arg2108Ser | LB | LB | -0.02 | -0.314 | -0.078 | 0.40 | 0.15 | -0.669* | -0.517* | 0.86 |



**Supplementary Figure 3. Proteomics-informed and structure-based predictions for the 30 selected *F5* missense variants.**
Each row represents one amino-acid substitution. ESM-1b and ESM-1v proteomics-informed classifications are shown as ordered categorical annotations (LB, likely benign; INT, intermediate; LD, likely deleterious; LD*, likely deleterious, strict). Structure-based predictions are shown separately for factor V (PDB 7KVE; 3.3 Å) and activated factor V (FVa; PDB 7KXY; 4.4 Å), with one column for each predictor (DDMut, DynaMut2, DUET, and PoPMuSiC). For structural predictions, cell color indicates the predicted direction according to the supplied effect label (red, destabilizing; green, stabilizing), and color intensity represents score magnitude relative to the method-specific cutoff, capped at two times the cutoff. Raw scores are printed within cells; an asterisk indicates that the absolute score meets or exceeds the cutoff (0.5 for DDMut, DynaMut2 and DUET; 1.0 for PoPMuSiC). Color intensity should be compared within predictor columns, not across methods. Grey cells marked NA indicate unavailable scores; × indicates a non-numeric tool output/error. ESM categories and structural predictions are computational evidence, not measured FV concentrations or clinical classifications.
